# Biased and variable: pictorial blood loss estimates from photographs of used menstrual pads compared with alkaline hematin

**DOI:** 10.64898/2026.11.25.26369011

**Authors:** Ayla Apsey, Asiyah Awais, Daniel Burnett

## Abstract

**STUDY QUESTION:** How accurate and how variable are lay raters’ estimates of menstrual blood loss when they apply a pictorial blood loss assessment chart (PBLAC) to photographs of used pads?

**SUMMARY ANSWER:** Raters captured only about 62% of the blood measured by alkaline hematin, classified only 47.1% of their ratings of heavy cycles as heavy and gave estimates that varied substantially between raters and between sessions.

**WHAT IS KNOWN ALREADY:** Pictorial charts are widely used to estimate menstrual blood loss, but their accuracy against alkaline hematin varies, and it is unclear how consistently different people score the same product.

**STUDY DESIGN, SIZE, DURATION:** Cross-sectional online study of reliability and agreement with a repeated assessment, conducted in November 2026 according to a written protocol.

**PARTICIPANTS/MATERIALS, SETTING, METHODS:** Sixty-nine women recruited through social media rated photographs of the same 117 used pads from eight cycles of a validation study in which every pad had been measured by alkaline hematin, and 44 repeated the ratings about 2 weeks later. The pad users’ own in-hand scores served as a comparator.

**MAIN RESULTS AND THE ROLE OF CHANCE:** Raters’ cycle estimates captured 62% (95% CI 60–65%) of the alkaline hematin volume (mean bias −44.1 ml; 95% limits of agreement −100.5 to +12.3 ml), and sensitivity for heavy menstrual bleeding (>80 ml) was 47.1%. Choosing the picture closest to each pad’s alkaline hematin volume would have produced a shortfall equal to 58% of the raters’ shortfall, and the users’ in-hand scores were also low (mean bias −38.2 ml). Krippendorff’s α was 0.86 (95% CI 0.82–0.89) and the test–retest intraclass correlation 0.90, but in absolute terms raters’ estimates of the same cycle had a pooled between-rater SD of 18.4 ml (up to 32.1 ml for a single cycle); among the 44 raters who repeated the task, the within-rater SD was 10.7 ml, and 6% of classifications changed on retest.

**LIMITATIONS, REASONS FOR CAUTION:** A limited number of cycles were chosen from the original study to represent different cycle volumes; had other cycles been chosen, the results might have been better or worse. All pads were of one brand, only two cycles were not heavy, and raters scored photographs rather than handling pads.

**WIDER IMPLICATIONS OF THE FINDINGS:** With the pictogram evaluated here, scoring of pad photographs systematically underestimated blood loss, partly because of the chart’s fixed picture volumes, and estimates of the same cycle differed by tens of millilitres between raters and between sessions. High agreement statistics should not be taken as evidence that a chart accurately identifies blood loss above 80 ml per cycle.

**STUDY FUNDING/COMPETING INTEREST(S):** This study was funded by the Eunice Kennedy Shriver National Institute of Child Health and Human Development of the National Institutes of Health (NIH grant R44HD102235-03, awarded to TheraNova). A.Aw. and D.B. are co-founders of Quantiflow, which develops image-based methods for measuring menstrual blood loss, including the algorithm evaluated in the source study of the photographs used here.

Quantiflow currently operates as a project of TheraNova, which holds the NIH grant that funded this study. Quantiflow is expected to be incorporated as an independent company in which A.Aw. and D.B. will hold equity. A.Aw. and D.B. have been compensated by TheraNova within the past 36 months. D.B. is a named inventor on a pending patent application related to Quantiflow’s image-analysis algorithm. All other authors declare no competing interests.

**TRIAL REGISTRATION NUMBER:** N/A.

**WHAT DOES THIS MEAN FOR PATIENTS?:** Heavy periods are common, but they are often missed because it is hard to judge how much blood is lost. The most accurate measurement needs every used pad to be tested in a laboratory, which is rarely practical, so clinics and research studies often use picture charts instead. A person compares each used pad with a set of pictures, and each picture stands for an amount of blood.

We showed 69 women photos of the same 117 used pads from eight real periods, where the blood in every pad had already been measured in a laboratory. Nearly everyone’s estimates were too low, and about half of the time a heavy period would have been called normal. The estimates also varied a lot: different women often gave the same period quite different totals, and many women’s totals changed when they repeated the task 2 weeks later. Part of the problem is the chart itself, because its most soaked picture stands for less blood than many real pads hold.

Picture charts may still be useful, but a low score should not be taken as proof that periods are not heavy.

## Introduction

Heavy menstrual bleeding affects an estimated 18–32% of women but often goes unrecognized, because people’s sense of their own blood loss agrees poorly with measured loss (Singh *et al*., 2022). It is defined in research as menstrual blood loss of more than 80 ml per cycle and clinically as bleeding that affects a person’s physical, social, emotional or material quality of life (Hallberg *et al*., 1966; Munro *et al*., 2018; NICE, 2018).

The alkaline hematin method is the reference standard for measuring menstrual blood loss (Hallberg and Nilsson, 1964), but it requires every used product to be collected and processed in a laboratory, so it is rarely used outside research (Magnay *et al*., 2018). Pictorial blood loss assessment charts (PBLACs), in which each picture of a used product stands for an amount of blood, are the practical alternative (Higham *et al*., 1990; Wyatt *et al*., 2001; Magnay *et al*., 2013, 2014). Compared with alkaline hematin, however, their sensitivity for heavy menstrual bleeding varies widely, and larger losses tend to be underestimated (Magnay *et al*., 2020).

Most validation studies compare each woman’s chart score with alkaline hematin measured on her own products. Agreement between different people scoring the same products has been studied with towels prestained with known volumes (Magnay *et al*., 2013), but not with a large panel of lay raters scoring the same real used pads, and it is unclear how much of the error comes from the chart’s fixed picture volumes. Scoring photographs of used pads would allow remote assessment, and an algorithm that estimates blood loss from such photographs has been validated against alkaline hematin (Fahey *et al*., 2026), but pictorial scoring of photographs has not been tested in the same way.

The primary objective of this study was to measure the reliability of PBLAC scoring of photographs of used pads and its agreement with alkaline hematin. Secondary objectives were to estimate how much of the shortfall comes from the chart’s fixed picture volumes and to compare raters’ scores with the pad users’ own in-hand scores.

## Materials and methods

This was a cross-sectional online study of reliability and agreement with a repeated assessment, in which every rater scored every image. The study followed a written protocol (version 2, 10 October 2026; Supplementary Data) that specified the objectives, outcomes and analysis plan before recruitment began. The study was not registered and is reported according to the Guidelines for Reporting Reliability and Agreement Studies (Kottner *et al*., 2011; Supplementary Table SVI). It was reviewed by Rapid IRB (IRB00014585; FWA00035509) and determined to be exempt on 22 October 2026. Before registering, participants read a Privacy Notice (Supplementary Text), and continuing past the notice constituted consent. Participants who completed both sessions were eligible for a US$15 gift card.

Raters were recruited through posts on Instagram and LinkedIn, and all accounts were created on 2–3 November 2026. Eligible raters were aged 18 years or older, self-identified as women, had menstruated at least once and were willing to view photographs of used pads. No formal sample-size calculation was performed; we aimed for 50 raters, and the protocol set a minimum of about 30. Because recruitment through social media attracts automated and fraudulent sign-ups (Pozzar *et al*., 2020), the survey logged IP addresses, browser information and timestamps, and accounts were excluded under five data-quality rules covering data-centre IP addresses, bursts of near-simultaneous sign-ups, ratings unrelated to blood volume and sign-ups during an overnight window in which every other account had been flagged (Supplementary Methods; Supplementary Table SII). The protocol listed the types of check, but the cut-offs were set after enrolment had closed. Raters who did not rate every pad in the first session were excluded.

The photographs came from a prospective three-site validation study of a photo-based method for measuring menstrual blood loss (Fahey *et al*., 2026). In that study, participants photographed the front and back of each used Always Ultra-Thin pad on a calibration mat with a smartphone application and returned the pads for alkaline hematin analysis by an independent laboratory.

The study team chose eight cycles from that study’s validation set, which had not been used to develop its algorithm, to represent a range of cycle volumes, including both heavy and non-heavy cycles. The image set contained 117 pads (53 long and 64 overnight) from eight participants. For each cycle, the reference total was the sum of the alkaline hematin volumes of the photographed pads. In two heavy cycles (Table II), the participant reported pads that were not returned for analysis, so these totals are minimum values; both still exceeded 80 ml.

Raters used the menstrual pictogram for pads containing superabsorbent polymers (Magnay *et al*., 2013, 2014), referred to here as the PBLAC. It has five pictures for each pad type, from least to most blood, and each picture stands for a set volume: 0.5, 1.5, 3.5, 6.5 and 12.5 ml for long pads and 0.5, 2.0, 4.5, 8.0 and 14.0 ml for overnight pads (Magnay *et al*., 2014). After a short questionnaire and written instructions (Supplementary Text), raters saw the back and front photographs of each pad beside the five pictures for that pad type and chose the closest match, judging mainly from the back of the pad, as the pictogram instructs (Singh *et al*., 2022). Raters never saw the volumes. Pads were shown cycle by cycle in the order in which they had been used, and the order of the eight cycles was counterbalanced across raters (Supplementary Table SI). Fourteen days after completing the survey, raters were invited to repeat it, with the order of cycles reversed. In the source study, the pad users had also chosen a picture from the same pictogram for each pad at the time of use, and these in-hand scores were converted with the same volumes.

Each choice was converted to the volume of its picture, and a rater’s cycle estimate was the sum of these volumes. Heavy menstrual bleeding was defined as more than 80 ml per cycle. Inter-rater reliability was measured with Krippendorff’s α for ordinal data (Hayes and Krippendorff, 2007) and with two-way random-effects intraclass correlation coefficients for absolute agreement (ICC) (McGraw and Wong, 1996; Koo and Li, 2016). Because reliability coefficients depend on the range of the items rated, we also report variability in millilitres: the between-rater SD of each cycle’s estimates, pooled across cycles as the root-mean-square, and the within-rater SD of cycle totals (the square root of half the mean squared difference between sessions).

Agreement with alkaline hematin was assessed with Bland–Altman analysis, with bias defined as the mean difference (estimate minus alkaline hematin) and 95% limits of agreement (Bland and Altman, 1986). Because every rater scored every pad, the raters’ limits of agreement were estimated with a variance-components model that accounts for repeated measurements (Bland and Altman, 2007). Confidence intervals for cycle-level results were obtained by resampling raters, so they apply to the eight cycles studied and do not include uncertainty from sampling other cycles. Sensitivity and specificity for heavy menstrual bleeding were pooled across rater–cycle pairs, and agreement between raters on this classification was measured with Fleiss’ κ (Fleiss, 1971). To estimate the contribution of the chart’s fixed volumes, each pad was also assigned the picture whose volume was closest to its alkaline hematin volume (the ‘closest picture’). This minimizes the error for each pad but not necessarily for a whole cycle, because errors on different pads can cancel. Test–retest reliability was assessed with the proportion of identical choices, weighted κ and the ICC. The users’ in-hand scores were compared with alkaline hematin in the same way. Further details are given in Supplementary Methods. Analyses were conducted in Python 3.13.

## Results

A total of 169 accounts were created. Of these, 62 (37%) were flagged by the data-quality checks and 3 were study-team test accounts (Fig. 1). Of the remaining 104 accounts, 3 never started rating and 32 stopped before rating every pad, leaving 69 raters and 8,073 ratings. The raters had a median approximate age of 28 years (range 19–49), and 54 (78%) usually used pads (Table I). The retest was completed by 44 raters (64%), a median of 15.0 days after the first session.

**Figure 1.**
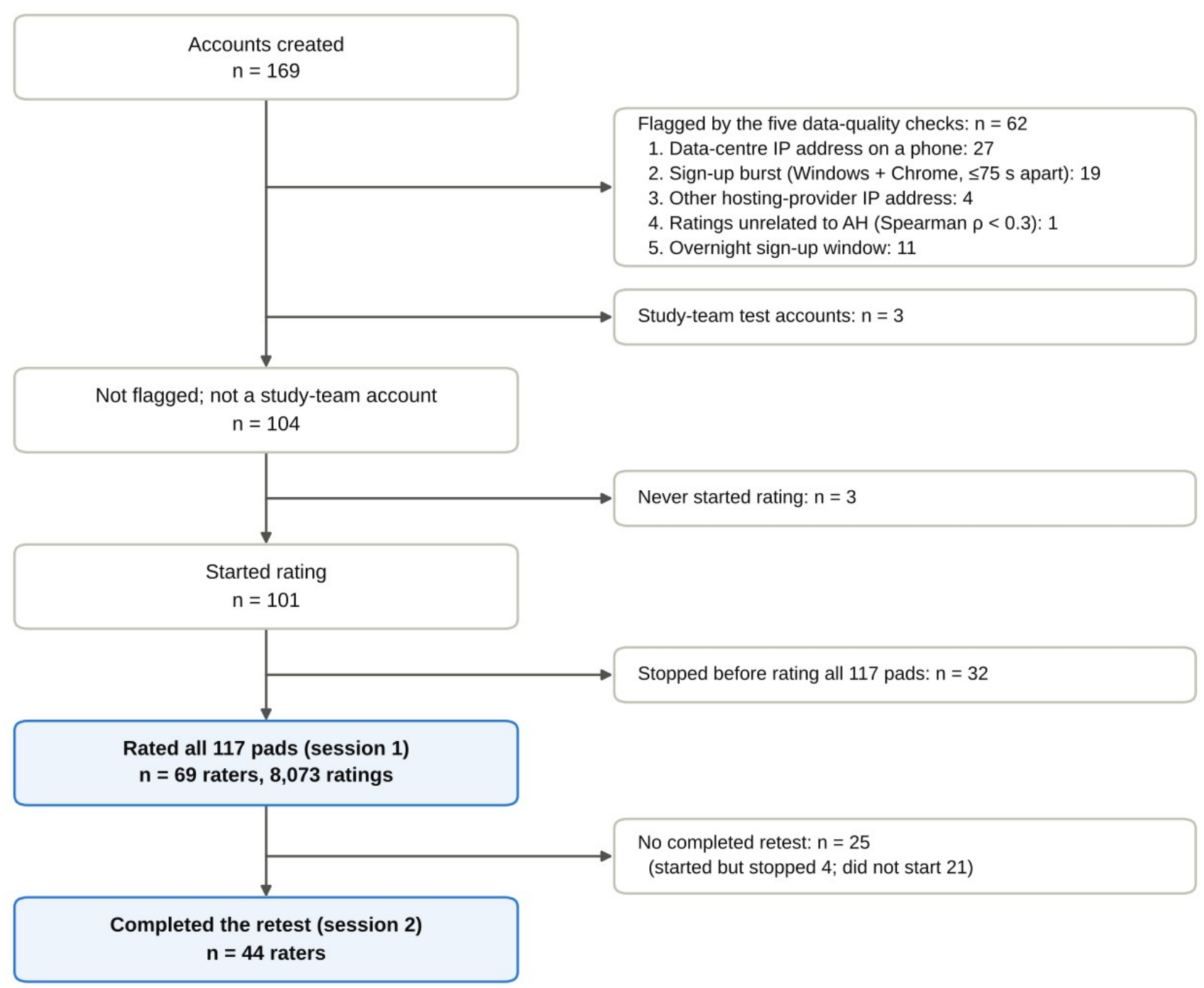
Flow of participants through the study. Accounts flagged by the data-quality checks are counted under the first rule they met (Supplementary Methods). *Alt text:* Flow diagram. Of 169 accounts, 62 were flagged by five data-quality checks and 3 were study-team test accounts, leaving 104. Of these, 3 never started rating and 32 stopped early, leaving 69 raters with 8073 ratings. Of the 69, 44 completed the retest.

**Table I.** Characteristics of the raters.

| **Characteristic** | **All raters (n = 69)** | **Completed retest (n = 44)** |
|---|---|---|
| Approximate age, years, median (IQR) [range] | 28 (25–33) [19–49] | 28 (25–31) [21–48] |
| ***Race and ethnicity, n (%)<sup>a</sup>*** |  |  |
| White | 40 (58) | 26 (59) |
| Asian | 15 (22) | 12 (27) |
| Hispanic or Latina | 7 (10) | 4 (9) |
| Black or African American | 6 (9) | 3 (7) |
| Middle Eastern or North African | 2 (3) | 1 (2) |
| Other | 3 (4) | 3 (7) |
| Prefer not to say | 1 (1) | 0 (0) |
| ***Usual menstrual products, n (%)<sup>a</sup>*** |  |  |
| Pads | 54 (78) | 32 (73) |
| Tampons | 26 (38) | 16 (36) |
| Menstrual cup or disc | 23 (33) | 14 (32) |
| Period underwear | 23 (33) | 15 (34) |
| Other | 1 (1) | 1 (2) |
| ***Self-described usual flow, n (%)*** |  |  |
| Very light | 3 (4) | 3 (7) |
| Light | 7 (10) | 3 (7) |
| Moderate | 36 (52) | 25 (57) |
| Heavy | 12 (17) | 7 (16) |
| Very heavy | 5 (7) | 3 (7) |
| Varies significantly | 2 (3) | 1 (2) |
| No current periods | 4 (6) | 2 (5) |
| ***Told by a health professional that bleeding was heavy, n (%)*** |  |  |
| Yes | 15 (22) | 9 (20) |
| No | 50 (72) | 32 (73) |
| Not sure | 4 (6) | 3 (7) |
| ***Familiarity with PBLACs, n (%)*** |  |  |
| Never heard of them | 50 (72) | 33 (75) |
| Heard of them but never used one | 17 (25) | 10 (23) |
| Have used one | 2 (3) | 1 (2) |
| Registered on a mobile device, n (%) | 44 (64) | 28 (64) |
| Seconds per image, median (IQR)<sup>b</sup> | 2.3 (1.7–2.8) | 2.3 (1.7–2.8) |
| Session 1 duration, min, median (IQR) | 11.0 (8.6–13.2) | 11.2 (8.7–15.0) |
| Ratings changed before submission, % | 5.8 | 5.8 |

Age was approximated as 2026 minus birth year, so it may be 1 year too high for raters whose birthday fell after the survey. Device type was taken from browser information at registration. Timing variables refer to session 1.
<sup>a</sup>More than one option could be selected.
<sup>b</sup>Median across raters of each rater’s median time per image.
PBLAC, pictorial blood loss assessment chart.

Cycle totals ranged from 56 to 200 ml, and 6 of the eight cycles were heavy (Table II). A quarter of the pads (29) held more blood than the chart’s top picture represents, and these pads held 60% of all the blood in the image set.

**Table II.** The eight menstrual cycles and how they were scored.

| **Cycle** | **Pads, n (long/ overnight)** | **Pads above top picture, n<sup>a</sup>** | **AH total, ml<sup>b</sup>** | **Raters’ estimate, mean (SD), ml** | **Raters’ range, ml** | **Raters’ mean, % of AH** | **Raters classifying as HMB, %** | **Closest picture, ml<sup>c</sup>** | **User in hand, ml<sup>d</sup>** |
|---|---|---|---|---|---|---|---|---|---|
| 1 | 18 (8/10) | 0 | 56.2 | 33.6 (9.7) | 11.0–60.0 | 60 | 0 | 54.0 | 41.5 |
| 2 | 8 (6/2) | 2 | 69.1 | 37.8 (9.5) | 14.0–55.5 | 55 | 0 | 51.5 | 40.5 |
| 3 | 9 (6/3) | 3 | 94.0 | 63.5 (12.3) | 32.5–87.0 | 68 | 4 | 66.0 | 77.0 |
| 4 | 13 (4/9) | 4 | 107.5 | 62.5 (13.4) | 28.5–106.0 | 58 | 12 | 91.5 | 69.0 |
| 5 | 8 (5/3) | 5 | 117.0 | 95.1 (9.3) | 45.0–104.5 | 81 | 94 | 80.0 | 93.5 |
| 6 | 7 (3/4) | 5 | 127.0 | 61.6 (8.0) | 31.0–75.0 | 48 | 0 | 73.0 | 46.0 |
| 7 | 32 (12/20) | 3 | 167.0 | 115.3 (31.9) | 55.5–223.0 | 69 | 86 | 135.0 | 179.5 |
| 8 | 22 (9/13) | 7 | 199.8 | 115.4 (32.1) | 56.5–180.5 | 58 | 87 | 183.0 | 85.5 |
| All | 117 (53/64) | 29 | 937.8 | 584.8 | – | 62 | – | 734.0 | 632.5 |

Cycles are numbered in order of AH total. Cycles 3–8 exceeded 80 ml (heavy menstrual bleeding, HMB) by AH.
<sup>a</sup>Pads whose AH volume exceeded the volume of the top picture (12.5 ml for long pads; 14.0 ml for overnight pads).
<sup>b</sup>Sum of the AH volumes of the photographed pads. In cycles 6 and 7, the participant reported pads that were not returned for analysis, so these totals are minimum values; both exceed 80 ml.
<sup>c</sup>Total if the picture closest to each pad’s AH volume had been chosen for every pad. This minimizes the error for each pad, not necessarily for the cycle.
<sup>d</sup>Pad user’s own picture choices, recorded in the source study when each pad was used.
Totals may differ from the sum of the rows because of rounding. AH, alkaline hematin.

Krippendorff’s α across all pads was 0.86 (95% CI 0.82–0.89), and the ICC for picture categories was 0.86 (95% CI 0.83–0.89) (Table III). These coefficients mainly reflected the wide range of pad volumes. Within narrow volume bands, α was only 0.33–0.51 (Supplementary Table SIII), and on average two raters chose different pictures for 41% of pads.

**Table III.** Reliability of pictorial estimates and agreement with alkaline hematin.

| **Measure** | **Estimate** | **95% CI, LoA or IQR** |
|---|---|---|
| ***Inter-rater reliability (69 raters, 117 pads)*** |  |  |
| Krippendorff’s α (ordinal), all pads | 0.86 | 0.82–0.89 |
| Krippendorff’s α, long pads (n = 53) | 0.89 | 0.84–0.92 |
| Krippendorff’s α, overnight pads (n = 64) | 0.83 | 0.76–0.86 |
| ICC(A,1), picture category | 0.86 | 0.83–0.89 |
| ICC(A,1), pad volume | 0.82 | 0.78–0.86 |
| ICC(A,1), cycle total | 0.75 | 0.56–0.93 |
| ICC(C,1), cycle total | 0.84 | 0.69–0.96 |
| Pairs of raters choosing the same picture, % | 59 | – |
| Pairs of raters within one picture, % | 95 | – |
| Pairwise weighted κ, median (IQR) | 0.88 | 0.83–0.90 |
| Fleiss’ κ, HMB classification | 0.76 | – |
| ***Agreement with AH*** |  |  |
| Pad level: bias, ml (95% LoA) | −3.0 | −12.5 to +6.4 |
| Cycle level: bias, ml (95% LoA) | −44.1 | −100.5 to +12.3 |
| Cycle level: bias, ml (95% CI) | −44.1 | −47.2 to −41.2 |
| AH volume captured, % | 62 | 60–65 |
| Rater–cycle estimates below AH, n/N (%) | 547/552 (99) | – |
| HMB sensitivity, % | 47.1 | 43.7–50.5 |
| HMB specificity, % (2 non-HMB cycles) | 100 | – |
| HMB accuracy, % | 60.3 | 57.8–62.9 |
| Closest picture: cycle bias, ml (95% LoA) | −25.5 | −56.6 to +5.6 |
| Closest picture: AH captured, %; cycles correctly classified | 78; 5/8 | – |
| Users in hand: cycle bias, ml (95% LoA) | −38.2 | −117.6 to +41.3 |
| Users in hand: AH captured, %; cycles correctly classified | 67; 5/8 | – |
| ***Test–retest reliability (44 raters)*** |  |  |
| Same picture in both sessions, % | 69 | – |
| Within one picture, % | 98 | – |
| Weighted κ per rater, median (IQR) | 0.91 | 0.88–0.93 |
| ICC(A,1), picture category | 0.91 | 0.90–0.91 |
| Cycle total: mean change, ml (95% LoA) | −2.2 | −31.8 to +27.5 |
| ICC(A,1), cycle total | 0.90 | 0.88–0.92 |
| Within-rater SD / between-rater SD of cycle totals (same 44 raters, session 1), ml | 10.7 / 18.0 | – |
| Same HMB classification, % of rater–cycle pairs | 94 | – |

Limits of agreement (LoA) were estimated from crossed variance components (rater, pad or cycle, residual), accounting for repeated measurements. 95% CIs for α were obtained by bootstrapping pads, and those for cycle-level bias, AH captured and HMB classification by bootstrapping raters; these CIs are conditional on the eight cycles studied and do not include uncertainty from sampling other cycles. ICC CIs are F-based. Within-rater SD is the square root of half the mean squared difference between sessions; between-rater SD is the root-mean-square of the eight cycles’ between-rater SDs in session 1.
AH, alkaline hematin; HMB, heavy menstrual bleeding (>80 ml); ICC(A,1), two-way random-effects absolute-agreement single-rater intraclass correlation; ICC(C,1), consistency form.

Every rater ranked the pads in close to the right order (Spearman ρ 0.84–0.93), but estimates were consistently low. The mean bias was −3.0 ml per pad (95% limits of agreement −12.5 to +6.4 ml), and underestimation grew with pad volume. Raters captured 97% of the alkaline hematin volume in pads holding less than 2 ml but only 53% in pads holding 15 ml or more (Fig. 2). When raters did not choose the closest picture, they chose a lower picture 4.6 times as often as a higher one.

**Figure 2.**
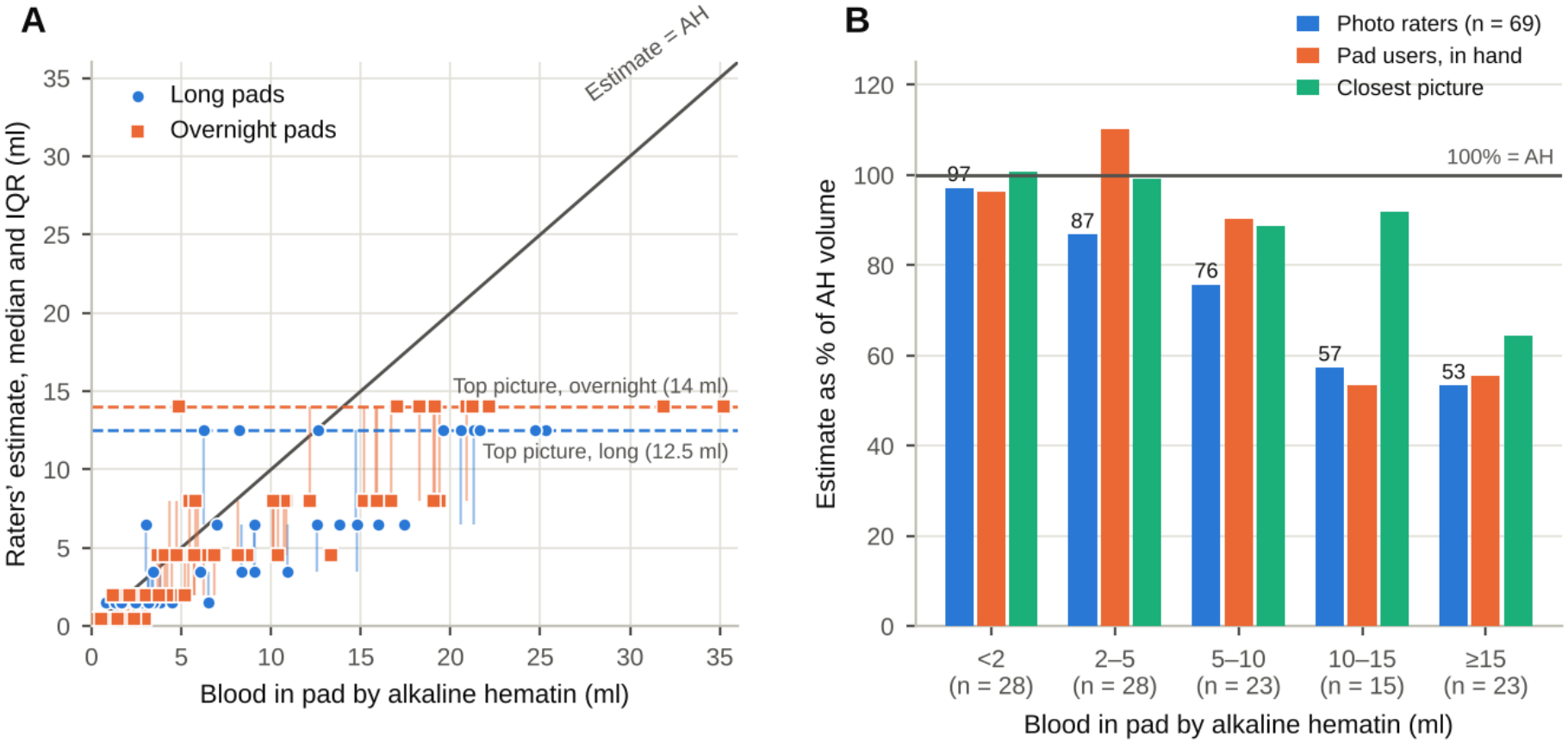
Pad-level agreement with alkaline hematin. (A) Median rater estimate (whiskers, interquartile range across 69 raters) for each of the 117 pads against its alkaline hematin (AH) volume, by pad type. The solid line shows perfect agreement, and the dashed lines show the volumes of the top pictures for long (12.5 ml) and overnight (14.0 ml) pads. (B) Estimate as a percentage of AH by pad volume for photo raters, the pad users’ in-hand scores and the closest picture (the picture whose volume is nearest each pad’s AH volume). *Alt text:* Panel A is a scatter plot in which estimates rise with AH volume up to about 12 to 14 ml and then flatten at the top picture’s volume, falling increasingly below the line of perfect agreement. Panel B is a grouped bar chart showing that raters’ estimates fell from 97% of AH in pads with less than 2 ml to 53% in pads with 15 ml or more.

At the cycle level, raters’ estimates captured 62% of the alkaline hematin volume (95% CI 60– 65%), and 547 of the 552 rater–cycle estimates (99%) fell below it (Fig. 3A). The mean bias was −44.1 ml per cycle, with 95% limits of agreement of −100.5 to +12.3 ml; because both the underestimate and the spread grew with volume, these limits summarize the image set as a whole rather than applying equally at every volume. Estimates of the same cycle varied widely between raters, with a pooled between-rater SD of 18.4 ml and up to 32.1 ml for a single cycle (Table II); the 167 ml cycle, for example, was estimated at anywhere from 56 to 223 ml. Sensitivity for heavy menstrual bleeding was 47.1% (95% CI 43.7–50.5%), and specificity was 100%, although only two cycles were not heavy. Whether a heavy cycle was recognized depended mainly on the cycle, and no rater classified the 127 ml cycle as heavy (Fig. 3B); most raters (47 of 69) recognized exactly three of the six heavy cycles. Raters often agreed with one another on these classifications (Fleiss’ κ 0.76), even when most of them were wrong.

**Figure 3.**
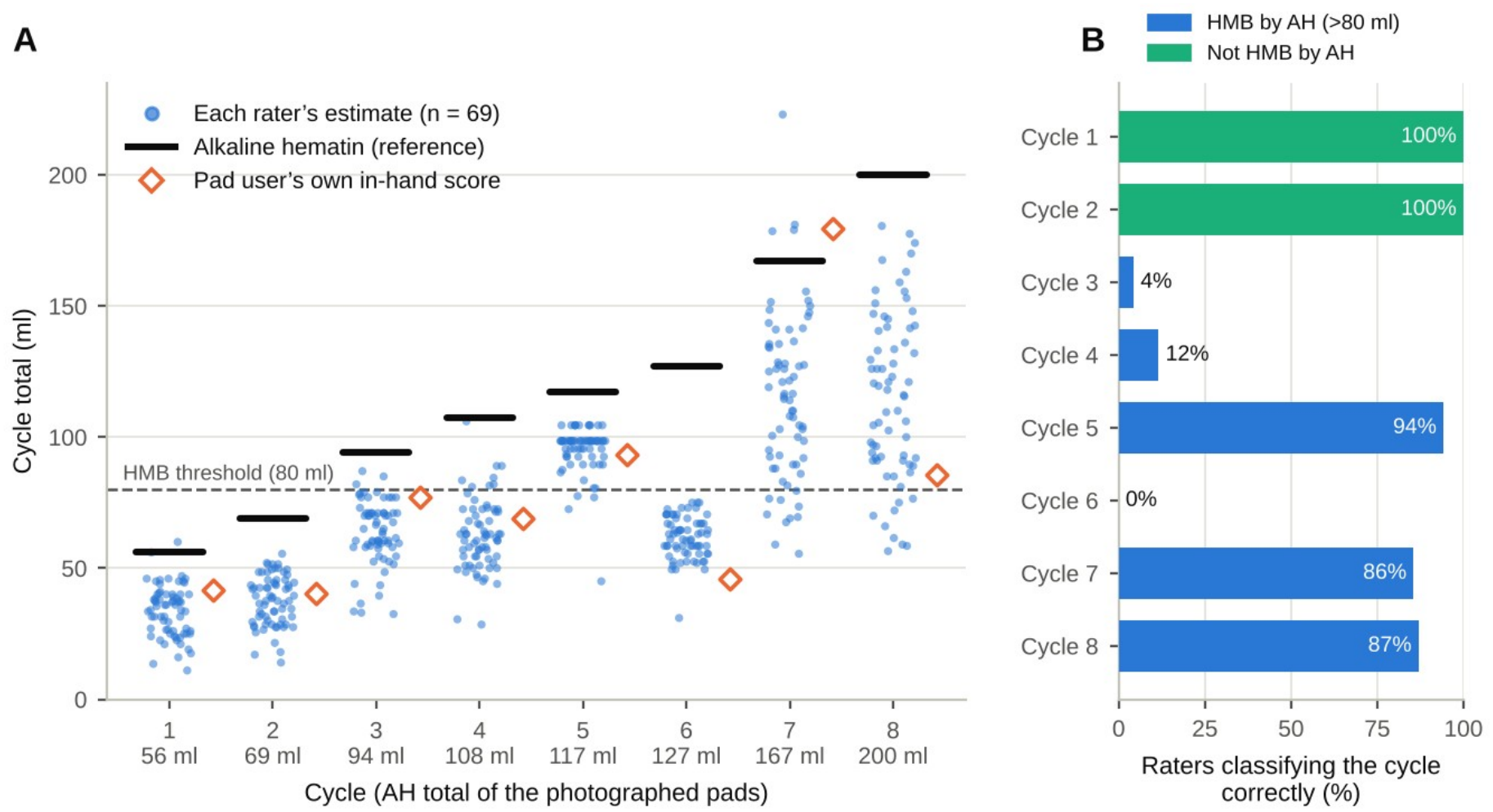
Cycle estimates and classification of heavy menstrual bleeding (HMB). (A) Each rater’s estimate for each cycle (dots; horizontal jitter added), the alkaline hematin (AH) total (black bar) and the pad user’s in-hand total (open diamond), with cycles ordered by AH volume. The dashed line marks 80 ml. (B) Percentage of the 69 raters who classified each cycle correctly, colored by its AH status. *Alt text:* Panel A shows that nearly all rater estimates for all eight cycles lie below the AH value, with wide spread for the two largest cycles. Panel B shows that all raters correctly classified the two non-HMB cycles, most correctly classified three HMB cycles, and few or none correctly classified the other three HMB cycles (94, 108 and 127 ml).

Part of this shortfall came from the chart’s fixed picture volumes. Choosing the closest picture for every pad would have captured 78% of the alkaline hematin volume, with a mean bias of −25.5 ml per cycle (Fig. 4). This shortfall of 25.5 ml per cycle is equal to 58% of the raters’ shortfall, and the raters’ actual choices added a further 18.7 ml. The closest picture is not the best possible cycle estimate: for the 117 ml cycle, the raters’ mean estimate (95.1 ml) was closer to alkaline hematin than the closest-picture total (80.0 ml). For two cycles (117 and 127 ml), even choosing the top picture for every pad (104.5 and 93.5 ml) could not have reached the alkaline hematin total. The pad users’ own in-hand scores were also low, capturing 67% of the alkaline hematin volume and correctly classifying 5 of the 8 cycles.

**Figure 4.**
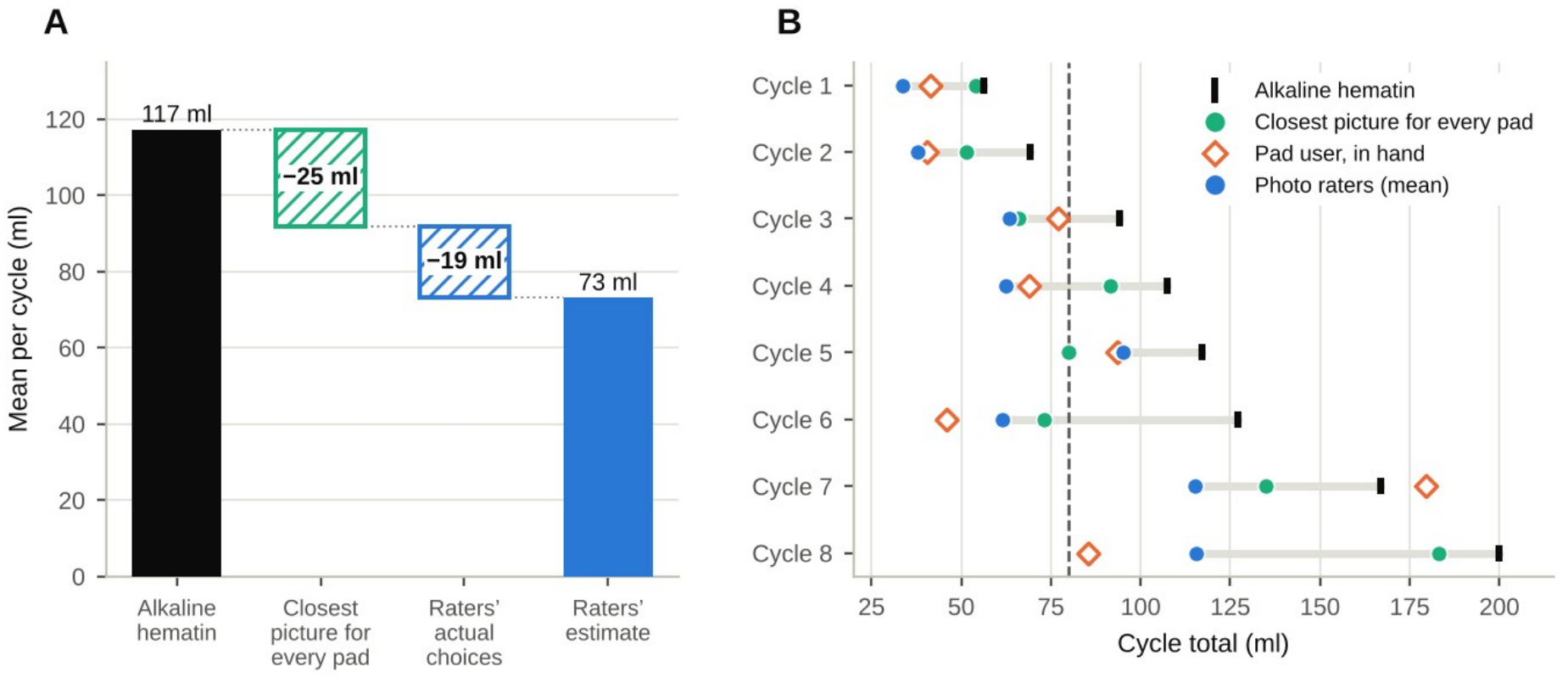
Shortfall with the closest picture and with raters’ choices. (A) Mean cycle total by alkaline hematin (AH), the shortfall when the closest picture is chosen for every pad, the further shortfall with raters’ actual choices and the raters’ mean estimate. (B) For each cycle, AH, the closest-picture total, the pad user’s in-hand total and the raters’ mean estimate. The dashed line marks 80 ml. *Alt text:* Panel A is a waterfall chart: the mean AH total of 117 ml falls by 25 ml when the closest picture is chosen for every pad and by a further 19 ml with raters’ actual choices, to 73 ml. Panel B is a dot plot showing that the closest-picture totals and the raters’ mean estimates lie below AH for all eight cycles, and the pad users’ in-hand totals for seven of the eight, most of all for the larger cycles.

Raters’ estimates also changed between sessions. On retest, raters chose a different picture for 31% of pads, and the within-rater SD of cycle totals was 10.7 ml (compared with a between-rater SD of 18.0 ml among the same raters in the first session), with 95% limits of agreement between sessions of −31.8 to +27.5 ml. Overall, 6% of rater–cycle pairs changed classification between sessions (Fig. 5). The ICC for cycle totals was 0.90 (95% CI 0.88–0.92), and the underestimate persisted in the second session. Rater characteristics were not associated with the size of the underestimate (Supplementary Table SIV). Adding back the accounts excluded by the data-quality checks, including the two whose ratings were unrelated to alkaline hematin, did not change the findings (Supplementary Table SII).

**Figure 5.**
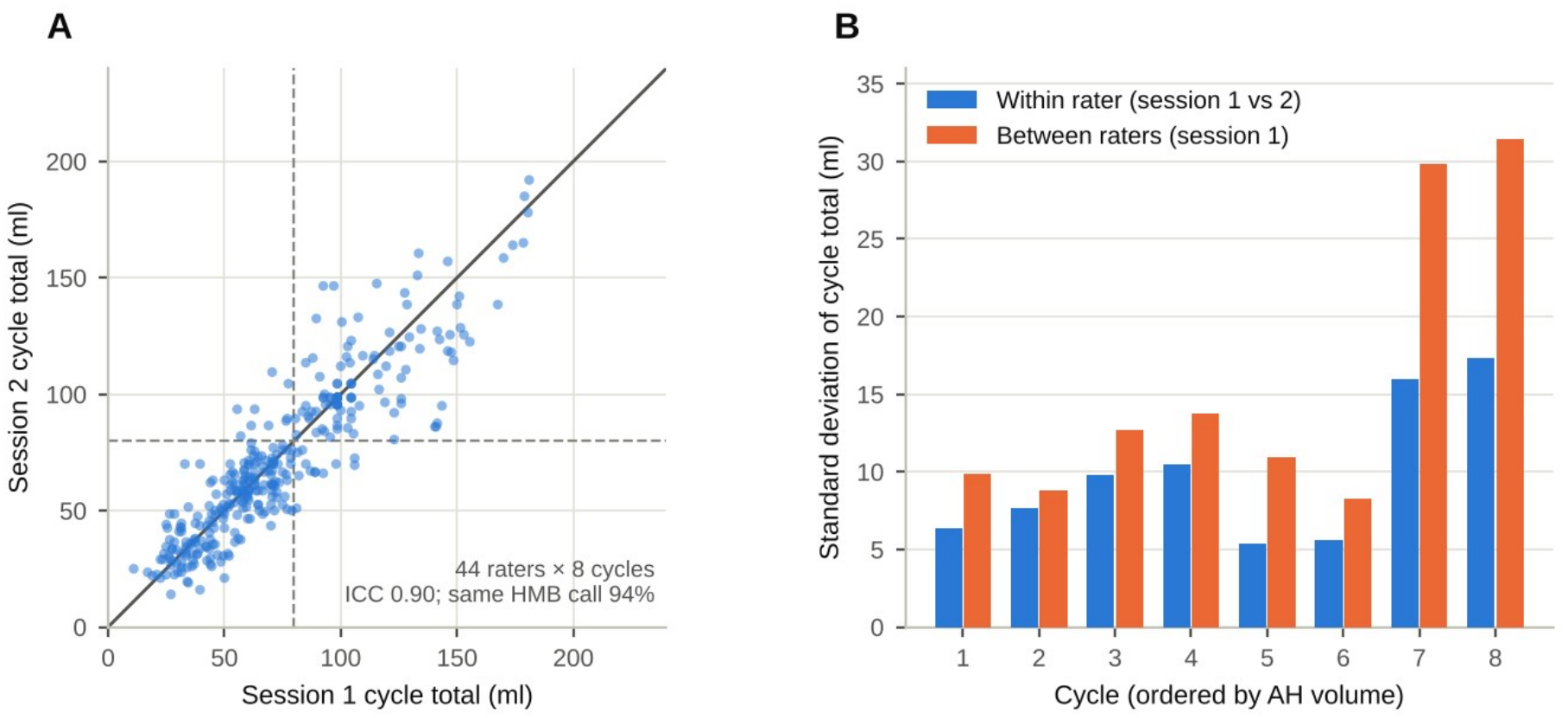
Variability between sessions and between raters, in the 44 raters who completed both sessions. (A) Cycle totals in session 2 against session 1 (352 rater–cycle pairs), with the line of identity and 80 ml thresholds; points in the off-diagonal quadrants changed classification. (B) Within-rater and between-rater standard deviations of cycle totals, by cycle. *Alt text:* Panel A is a scatter plot with points spread around the identity line; some rater–cycle pairs cross the 80 ml threshold between sessions. Panel B is a grouped bar chart showing that, for every cycle, the within-rater SD was smaller than the between-rater SD.

## Discussion

This study suggests that scoring photographs of used pads with this pictogram underestimates menstrual blood loss and varies considerably, both between raters and within the same rater over time. Almost every cycle estimate fell below the alkaline hematin volume, the shortfall grew with blood volume, and only 47.1% of ratings of heavy cycles classified them as heavy. The pad users’ own in-hand scores were similarly low, which shows that the underestimate is not unique to scoring photographs, although the two groups differed in too many ways to isolate the effect of the photographic format.

These findings are consistent with the known tendency of pictorial charts to underestimate larger losses (Magnay *et al*., 2020). The validation study of this pictogram reported a sensitivity of 82% after a correction for higher volumes (Magnay *et al*., 2014), but it compared each woman’s scores with her own products, whereas our image set was weighted towards heavy cycles and heavily soaked pads. Our design allowed the shortfall to be split into two parts. The first comes from the chart’s fixed picture volumes. Its top pictures stand for 12.5 and 14.0 ml, yet a quarter of the pads held more than this, and matching every pad to the picture nearest its volume would still have left a shortfall of about 25.5 ml per cycle, equal to more than half of the raters’ total shortfall. The second comes from raters’ choices, which erred on the low side far more often than on the high side. This split is descriptive rather than a separation of causes: the picture nearest a pad’s volume is not necessarily the one it most resembles, and errors on different pads can cancel within a cycle. A photograph may flatten the depth of staining, or raters may anchor on the lighter pictures, but our data cannot tell these apart.

It is important to note that high reliability coefficients do not mean that raters’ estimates are interchangeable in millilitres. The coefficients were in the range usually described as good, mainly because the pads differed so widely; within narrow volume bands, agreement was modest. In absolute terms, raters’ estimates of the same cycle had a pooled between-rater SD of 18.4 ml, and up to 32.1 ml for a single cycle, and the 95% limits of agreement for a rater rescoring the same cycle 2 weeks later were −31.8 to +27.5 ml. For a measure judged against an 80 ml threshold, differences of this size can change the classification, as happened for 6% of rater–cycle pairs on retest. Raters also agreed with one another on whether a cycle was heavy while being wrong together on half of the heavy cycles.

Strengths of this study include a large rater panel and a fully crossed design on real used pads, each with an alkaline hematin measurement; a comparison with the pad users’ own in-hand scores; counterbalanced cycle order, reversed at retest; and analyses that account for repeated measurements. Limitations include the image set. A limited number of cycles were chosen from the original study to represent different cycle volumes; had other cycles been chosen, the results might have been better or worse. Only two cycles were not heavy, so specificity is imprecise, all pads were of one brand, and the confidence intervals reflect variation between raters for these cycles only. In addition, raters scored photographs rather than handling pads, were a self-selected online sample and rated quickly (median 2.3 s per image), and only 64% of them completed the retest; because cycle order was reversed at retest, changes between sessions cannot be fully separated from order effects. The data-quality cut-offs were set after enrolment, although adding back the excluded accounts did not change the conclusions. Finally, the authors are affiliated with Quantiflow, which develops image-based methods for measuring menstrual blood loss.

From a clinical perspective, these results suggest that a low pictorial score should not be used to rule out heavy menstrual bleeding, and that a single score close to the 80 ml threshold is unreliable, because the same cycle can be scored tens of millilitres apart by different raters, or by the same rater on different days. Chart design could address part of the problem, for example with higher-volume top pictures, but it would not remove the variation between readers. Where accurate and reproducible volumes matter, objective measurement is needed. Overall, scoring pad photographs with this pictogram underestimated blood loss and varied considerably between and within raters, and high agreement statistics should not be taken as evidence that a chart accurately identifies blood loss above 80 ml per cycle.

## Supplementary data

Supplementary data are available online with this preprint.

## Data availability

The de-identified rating data, per-pad AH volumes and analysis code will be shared on reasonable request to the corresponding author. Photographs of used pads cannot be shared publicly because they come from source-study participants. E-mail addresses, IP addresses and browser information collected for data-quality review will not be shared.

## Acknowledgements

We thank the raters who took part in this study, and the participants and investigators of the source study (Fahey *et al*., 2026), whose photographs and alkaline hematin measurements made this work possible. A generative AI tool (Claude, Anthropic) was used to help write analysis code, prepare figures, and edit the text of this manuscript; the authors checked the code and its outputs against the data, reviewed the text and take full responsibility for the content.

## Authors’ roles

A.Ap. wrote the study protocol, obtained the ethics determination, led recruitment, carried out data-quality screening and statistical analysis, and drafted the manuscript. A.Aw. conceived the study, built the survey platform, supervised the study and critically revised the manuscript. D.B. contributed to the conception of the study and the interpretation of the results and critically revised the manuscript. All authors approved the final version.

