## Supplementary Data for "Biased and variable: pictorial blood loss estimates from photographs of used menstrual pads compared with alkaline hematin"

#### Supplementary Methods

Abbreviations used in the Supplementary Data: AH, alkaline hematin; HMB, heavy menstrual bleeding (>80 ml per cycle); ICC, intraclass correlation coefficient; LoA, limits of agreement; MBL, menstrual blood loss; PBLAC, pictorial blood loss assessment chart. Figure and table numbers without the prefix 'Supplementary' refer to the main text.

##### *Sample size*

No formal sample-size calculation was performed. We aimed for 50 raters, a number at which the 95% CI for the between-rater SD of cycle totals spans about 0.84 to 1.25 times the estimate; the protocol set a pragmatic minimum of approximately 30 raters completing the first session and allowed enrolment beyond it.

##### *Image set*

The photographs and AH measurements came from the validation set of the source study (Fahey *et al.*, 2026). Per pad, the AH volume had a median of 5.5 ml (IQR 2.0–12.5; range 0.01–35.2 ml). Cycles contained 7–32 pads, and their AH totals ranged from 56 to 200 ml; 6 of the eight cycles exceeded 80 ml (Table II). For each cycle, the reference total was the sum of the AH volumes of the photographed pads, so raters' estimates and the reference always covered exactly the same pads. In two cycles (cycles 6 and 7) the source-study participant reported pads that were not returned for AH measurement, so these two totals are minimum values for those participants' actual loss; both still exceeded 80 ml.

##### *Rating instrument*

Raters used the menstrual pictogram for pads containing superabsorbent polymers (Magnay *et al.*, 2013, 2014), referred to here as the PBLAC. It has five pictures from least to most blood, with separate sets for long and overnight pads. Each choice was converted to the blood volume assigned to that picture (Magnay *et al.*, 2014; Singh *et al.*, 2022): 0.5, 1.5, 3.5, 6.5 and 12.5 ml for long pads and 0.5, 2.0, 4.5, 8.0 and 14.0 ml for overnight pads. Raters saw only the five pictures for the pad's type and never saw the volumes. The survey had no items for clots, flooding or blood outside the pad, so cycle totals reflect only the blood represented by the pads. In the source study, the pad users had recorded their own choice from the same pictures in the study's diary application when each pad was used; these in-hand choices were converted with the same volumes.

##### ***Survey procedure***

The survey was a web application built for the study. After reading the Privacy Notice and registering with an e-mail address, participants answered a short questionnaire (birth year; race and ethnicity; usual menstrual products; self-described usual flow; whether a health professional had ever described their bleeding as heavy; and familiarity with PBLACs) and then read the rating instructions (Supplementary Text). They were asked to rate the back-of-pad photograph, because modern pads draw blood away from the top layer, so the top can look cleaner than the pad really is, and because the back appears more consistent across brands; this matches the pictogram's instruction to compare the underside of the product (Singh *et al.*, 2022). They were told to choose the picture that looked closest to the pad, that the pictures matched the pad type shown and that each group of pads was one person's period, not their own. There were no practice items, worked examples or feedback, and the instructions could be reopened at any time. Each rater completed the survey individually through their own account and could not see other raters' choices or any AH values.

Each rating screen showed the back photograph (on the left, or above on small screens), the front photograph, a LONG or OVERNIGHT label, the position in the survey (for example, 'Period 1 of 8'), the five pictures for that pad type and the prompt 'Looking at the back of pad image, select the matching pictogram.' Raters could go back and change earlier ratings before submitting; the application recorded the final choice, the time spent on each image and any changes.

Pads were presented in cycle blocks, in the order in which they had been used (from the source study's timestamps; pads without a timestamp were placed last in their cycle), and this within-cycle order was the same for every rater. The order of the eight cycles was counterbalanced with eight sequences (A–H) forming a Williams design, in which each cycle appeared once in each position and immediately followed every other cycle once (Supplementary Table SI). Sequences were assigned in rotation in the order in which raters started the survey.

For the retest, raters who had completed the first session were invited by e-mail 14 days after completing it. The second session used the same image sets and pictures, with the cycle blocks presented in the reverse of the rater's first-session order and the within-cycle order unchanged. Raters could not see their earlier answers and received no feedback. Retests completed by the data export on 23 November 2026 were analysed.

##### ***Data-quality checks***

The protocol listed the types of data-quality indicator to be checked: hosting-provider or data-centre IP addresses, synchronized registration patterns, repeated or suspicious device or network characteristics, abnormal survey timing or response behaviour, and other documented evidence of inauthentic participation. The survey therefore verified e-mail addresses and logged IP addresses, browser information and timestamps. The specific rules and cut-offs were set after enrolment had closed and all first sessions were complete, by one author (A.Ap.) who was not blinded to the ratings (rule 4 uses them). The rules were applied in order, and each account was counted under the first rule it met. (1) A phone connecting through an IP address owned by one of three data-centre providers (Clouvider, OVH or M247); eight IP addresses were each shared by two to five of these accounts, and no other account shared an IP address with any account. (2) A sign-up burst: a Windows computer using Chrome whose account was created within 75 s of another such account; any window from 75 to 90 s selected the same accounts. (3) Another hosting-provider IP address (IT7NET, Tzulo or Host Universal, or M247 on a Mac computer); Apple iCloud Private Relay and content-delivery networks (Fastly, Akamai and Google) were not treated as hosting providers, and one account on a hosting network that otherwise appeared genuine was not excluded (it did not complete the first session). (4) Ratings unrelated to blood volume: a Spearman correlation between the account's ratings and the pads' AH volumes below 0.3; no account that completed the session and was not flagged by rules 1–3 had a correlation between 0.18 and 0.73, so any cut-off in that range selects the same accounts. (5) Registration in an overnight window (from about 22:30 on 2 November to 09:30 on 3 November, Pacific time) in which every other account had been flagged by rules 1–4. Rule 5 relies on timing alone and is the least specific. Network ownership was looked up with an offline IP-address database (geoip2fast). Completion speed was not used as an exclusion criterion. Raters who did not rate all 117 pads in the first session were excluded from the analysis, as specified in the protocol.

##### *Outcomes*

At the pad level, the outcomes were the chosen picture (category 1–5) and its blood volume. A rater's cycle estimate was the sum of the volumes of that rater's choices for the pads of the cycle. Cycles were classified as HMB when the total exceeded 80 ml, both for AH and for each rater's estimate. Error was defined as the estimate minus AH, so negative values indicate underestimation.

##### *Statistical analysis*

*Inter-rater reliability.* We calculated Krippendorff's $\alpha$ for ordinal data on the picture categories (Hayes and Krippendorff, 2007), with a 95% CI from 2000 bootstrap resamples of pads, overall, by pad type and within AH volume bands. Two-way random-effects, absolute-agreement, single-rater intraclass correlation coefficients, ICC(A,1) (McGraw and Wong, 1996), were calculated for categories, pad volumes and cycle totals, together with the consistency ICC, ICC(C,1), for cycle totals, and interpreted following Koo and Li (2016). For all 2,346 pairs of raters we calculated the proportion of pads given the same picture or pictures one step apart and the quadratic-weighted $\kappa$. The variance of pad volume estimates was divided into components for pads, raters and residual error by two-way analysis of variance.

*Agreement with AH.* Because each pad and cycle was rated by all raters, rater–pad and rater–cycle differences are not independent. Following the protocol, we therefore estimated bias and 95% limits of agreement (LoA) with a crossed variance-components model of the differences (difference = bias + rater effect + pad or cycle effect + residual), an extension of the Bland–Altman method to repeated measurements (Bland and Altman, 1986, 2007): the LoA were the bias ± 1.96 times the square root of the summed variance components. The 95% CI for the pad-level bias was derived from the variance of the mean in the crossed design; CIs for cycle-level quantities came from 2000 bootstrap resamples of raters, since only eight cycles were available. Proportional bias was assessed by regressing the mean difference for each pad (n = 117) and each cycle (n = 8) on its AH volume. The proportion of AH captured was the sum of the estimates divided by the sum of AH. Results were also summarized by pad type and by pad AH volume (<2, 2 to <5, 5 to <10, 10 to <15 and ≥15 ml). To describe each rater's consistent tendency, we divided the variance of the log ratio of estimate to AH at the cycle level into rater, cycle and residual components, and we examined the LoA that would remain if all estimates were rescaled by a single correction factor.

*Closest-picture analysis.* For each pad we identified the picture whose volume was closest to its AH volume and summed these volumes per cycle ('closest picture'). This minimizes the error for each pad but not necessarily for a cycle, because errors on different pads can cancel. The difference between AH and the closest-picture estimate describes the shortfall associated with the chart's fixed volumes; the difference between the closest-picture estimate and the raters' estimates describes the further shortfall associated with raters' choices. We also calculated, for each cycle, the largest total the chart can give (the top picture for every pad). As specified in the protocol, this decomposition is descriptive rather than causal. Raters' choices were also classified as the closest picture, a lower picture or a higher picture.

*HMB classification.* Sensitivity, specificity and accuracy were pooled across rater–cycle pairs, with 95% CIs from 2000 bootstrap resamples of raters. We also report the proportion of raters classifying each cycle as HMB, the number of HMB cycles each rater identified and agreement between raters on HMB status (Fleiss' κ; Fleiss, 1971). Other thresholds (40–70 ml) were examined as exploratory analyses only.

*Users' in-hand scores.* The pad users' own choices were summed per cycle and compared descriptively with AH and with the raters' estimates (bias, LoA, HMB classification). At the pad level, we classified users' choices relative to the closest picture and compared them with the raters' median choice (proportion identical; quadratic-weighted κ). Because users and raters were not randomly assigned to in-hand or photo-based scoring, this comparison is not a controlled test of the two formats.

*Test–retest reliability.* For raters who completed both sessions, we calculated the proportion of pads given the same picture or pictures one step apart, each rater's quadratic-weighted κ, and ICC(A,1) across sessions for pad categories and cycle totals. The mean change in cycle totals between sessions and its LoA were estimated with the crossed variance-components model described above. The within-rater SD of cycle totals was calculated as the square root of half the mean squared difference between sessions and compared with the between-rater SD in session 1 for the same raters. We report the proportion of rater–cycle pairs with the same HMB classification in both sessions and the stability of each rater's overall proportion of AH captured (Spearman correlation and ICC). Raters who did and did not complete the retest were compared with the Mann–Whitney U test.

*Exploratory analyses.* We examined whether each rater's overall proportion of AH captured, and their Spearman correlation with AH, were associated with age, usual flow, clinician-reported heavy bleeding, familiarity with PBLACs, pad use, completion on a mobile device (from browser information at registration) and median time per image, using Mann–Whitney U, Kruskal–Wallis and Spearman tests. The effect of a cycle's position in the survey was assessed by linear regression of the log ratio of estimate to AH on position, with rater and cycle fixed effects. These analyses were not adjusted for multiple testing and are interpreted cautiously.

*Sensitivity analyses.* We repeated the main analyses after adding back (i) the accounts flagged only by the timing rule (rule 5) that completed the first session (ii) all flagged accounts that completed the first session and (iii) the two accounts whose ratings had a Spearman correlation with AH below 0.3 (one counted under rule 1 and one under rule 4).

Analyses used Python 3.13 with pandas 3.0, NumPy 2.5, SciPy 1.18, statsmodels 0.15, scikit-learn 1.9, pingouin 0.7 (Vallat, 2018) and krippendorff 0.9. Tests were two-sided with $\alpha = 0.05$.

#### Supplementary Results

##### *Participants*

Of 169 accounts, 62 (37%) were flagged by the data-quality checks: 27 by rule 1, 19 by rule 2, 4 by rule 3, 1 by rule 4 and 11 by rule 5 (Fig. 1); 60 of these had completed the first session. After the 3 study-team test accounts were removed, 104 accounts remained; 3 never started rating and 32 stopped before rating all pads, leaving 69 raters and 8,073 ratings. All 69 raters completed the first session on 2–3 November 2026, and 7–10 raters were assigned to each sequence (Supplementary Table SI).

The raters had a median age of 28 years (IQR 25–33; range 19–49) (Table I). In all, 40 (58%) identified as White, 15 (22%) as Asian, 7 (10%) as Hispanic or Latina and 6 (9%) as Black or African American. In all, 54 (78%) usually used pads, 17 (25%) described their usual flow as heavy or very heavy, 15 (22%) had been told by a health professional that their bleeding was heavy, and 50 (72%) had never heard of PBLACs. In total, 44 (64%) registered on a mobile device. Raters spent a median of 2.3 s on each image (IQR 1.7–2.8 s) and 11.0 min on the session (IQR 8.6–13.2 min), and 5.8% of ratings were changed before submission.

Of the 69 raters, 44 (64%) completed the retest, 4 started but did not finish and 21 did not start it. Raters who completed the retest were similar to the full group (Table I), and their overall estimates in session 1 captured a similar proportion of AH (median 63% versus 63% for those who did not; $P = 0.83$).

##### *The image set*

Of the 117 pads, 29 (25%; 15 long and 14 overnight) held more blood than the volume represented by the chart's top picture (12.5 ml for long and 14.0 ml for overnight pads), by a factor of up to 2.5. These pads held 60% of all the blood in the image set, and every cycle with more than 80 ml contained at least three of them (Table II).

##### *Inter-rater reliability*

Inter-rater reliability was high (Table III): Krippendorff's $\alpha$ was 0.86 (95% CI 0.82–0.89), and ICC(A,1) was 0.86 (95% CI 0.83–0.89) for picture categories and 0.82 (95% CI 0.78–0.86) for pad volumes. Agreement was higher for long pads ($\alpha$ 0.89, 95% CI 0.84–0.92) than for overnight pads ($\alpha$ 0.83, 95% CI 0.76–0.86). Any two raters chose the same picture for 59% of pads and pictures no more than one step apart for 95%; the median pairwise weighted $\kappa$ was 0.88 (IQR 0.83–0.90; range 0.54–0.96). A majority of raters chose the same picture for 103 pads (88%), yet 88 pads (75%) received three or more different pictures and 3 received all five. Of the variance in pad volume estimates, 82% was between pads, 4% between raters and 14% residual. Within narrow AH volume bands, $\alpha$ was only 0.33–0.51 (Supplementary Table SIII), showing that the high overall agreement largely reflected the wide range of pads in the set.

##### *Agreement with AH: pads*

Every rater's ratings ranked pads in the right order (Spearman $\rho$ with AH 0.84–0.93; median 0.89). The mean bias was −3.0 ml per pad (95% CI −3.8 to −2.2), with 95% LoA of −12.5 to +6.4 ml (Supplementary Fig. S1A). Underestimation grew with pad volume, by −0.52 ml for each additional ml of AH (95% CI −0.57 to −0.48; $P < 0.001$). Estimates captured 97% of AH in pads holding <2 ml, 87% for 2 to <5 ml, 76% for 5 to <10 ml, 57% for 10 to <15 ml and 53% for ≥15 ml, and the share of ratings below AH rose from 48% to 100% across these bands (Fig. 2). Raters captured 58% of AH in long pads and 65% in overnight pads. Raters chose the closest picture for 52% of ratings, a lower picture for 40% and a higher picture for 9%, so errors were 4.6 times as likely to be too low as too high. For pads holding more than the top picture's volume, raters chose the top picture 57% of the time, and their estimates captured 54% of AH.

##### *Agreement with AH: cycles*

Cycle estimates captured 62% of AH overall (95% CI 60–65%), ranging from 37% to 87% between raters (median 63%; Supplementary Fig. S2). Of the 552 rater–cycle estimates, 547 (99%) were below AH (Fig. 3A). The mean bias was −44.1 ml per cycle (95% CI −47.2 to −41.2), with 95% LoA of −100.5 to +12.3 ml (pooled LoA, ignoring repeated measurements, −98.4 to +10.1 ml; Supplementary Fig. S1B). The bias grew with cycle volume (−0.38 ml per ml of AH; 95% CI −0.64 to −0.12; $P = 0.01$; $n = 8$ cycles). Estimates of the same cycle varied between raters, with a between-rater SD of 8.0–32.1 ml (pooled, 18.4 ml); the 167 ml cycle was estimated at between 56 and 223 ml and the 200 ml cycle at between 57 and 181 ml (Table II). The absolute-agreement ICC for cycle totals was 0.75 (95% CI 0.56–0.93), lower than the consistency ICC of 0.84 (95% CI 0.69–0.96), indicating that raters ranked cycles similarly but differed in their overall level. Consistent with this, 38% of the variance in the log ratio of estimate to AH was attributable to raters, 30% to cycles and 32% to residual error. Rescaling all estimates by the average correction factor (1.60) would remove the mean bias but leave LoA of ±70 ml.

##### *Classification of HMB*

Sensitivity for HMB was 47.1% (95% CI 43.7–50.5%) and specificity 100%, but specificity rested on only two non-HMB cycles (138 rater–cycle pairs); overall accuracy was 60.3% (95% CI 57.8–62.9%). Whether an HMB cycle was identified depended mainly on the cycle (Fig. 3B): 94% of raters classified the 117 ml cycle as HMB, 87% the 200 ml cycle and 86% the 167 ml cycle, but only 12% the 108 ml cycle, 4% the 94 ml cycle and none the 127 ml cycle. The last of these had 7 pads with a mean of 18.1 ml, 5 of them above the top picture's volume. Raters identified a median of 3 of the 6 HMB cycles (47 raters identified exactly 3); no rater classified all 8 cycles correctly, the best identified 5 of the 6 HMB cycles, and 1 rater identified none. Raters agreed with each other on HMB status (Fleiss' κ 0.76) even for the cycles that most of them misclassified. In exploratory analyses on the same eight cycles, a 60 ml threshold gave a sensitivity of 78% and specificity of 100%, and a 50 ml threshold 94% and 95% (Supplementary Table SV).

##### *Closest-picture analysis and users' in-hand scores*

Choosing the closest picture for every pad would have captured 78% of AH, with a mean bias of −25.5 ml per cycle (LoA −56.6 to +5.6 ml) and correct HMB classification of 5 of the 8 cycles (one cycle's closest-picture total was exactly 80.0 ml). For the average cycle, AH was 117 ml, the closest-picture estimate 92 ml and the raters' estimate 73 ml (Fig. 4A): the closest-picture shortfall of 25.5 ml was therefore equal to 58% of the raters' shortfall, and raters' choices added a further 18.7 ml. The closest picture is not the best possible cycle estimate: for the 117 ml cycle, the raters' mean estimate (95.1 ml) was closer to AH than the closest-picture total (80.0 ml). The largest total the chart can give was below AH for two cycles (104.5 ml for the 117 ml cycle and 93.5 ml for the 127 ml cycle). The chart's limit was concentrated in the heaviest pads: the closest picture captured 64% of AH in pads holding ≥15 ml, compared with 89–101% below 10 ml (Fig. 2B).

The pad users' own in-hand scores captured 67% of AH, with a mean bias of −38.2 ml per cycle (LoA −117.6 to +41.3 ml), and classified 5 of the 8 cycles correctly (3 of the 6 HMB cycles) (Fig. 4B; Table II). At the pad level, users chose the closest picture for 54% of pads, a lower picture for 33% and a higher picture for 13%, and their choices correlated with AH (ρ 0.85). Users' choices were identical to the raters' median choice for 70% of pads (weighted κ 0.90).

##### ***Test–retest reliability***

The 44 raters who completed the retest did so a median of 15.0 days after the first session (IQR 14.5–17.2; range 14.1–19.8). They chose the same picture for 69% of pads and pictures no more than one step apart for 98%, with no systematic shift (mean change −0.04 categories); the median weighted $\kappa$ was 0.91 (IQR 0.88–0.93; range 0.78–0.96), and ICC(A,1) for pad categories was 0.91 (95% CI 0.90–0.91) (Table III). Cycle totals changed by a mean of −2.2 ml (95% CI −4.7 to 0.5), with LoA of −31.8 to +27.5 ml and ICC(A,1) of 0.90 (95% CI 0.88–0.92) (Fig. 5A). The within-rater SD of cycle totals (10.7 ml) was smaller than the between-rater SD in session 1 among the same raters (18.0 ml; Fig. 5B), and 94% of the 352 rater–cycle pairs received the same HMB classification in both sessions. The underestimate persisted (estimates captured 63% of AH in session 1 and 61% in session 2; sensitivity for HMB 47% and 46%), and each rater's overall level was moderately stable (Spearman $\rho$ 0.68; ICC 0.72, 95% CI 0.54–0.84).

##### ***Exploratory analyses***

The proportion of AH captured was not associated with self-described heavy or very heavy flow (median 68% versus 63%; $P = 0.35$), clinician-reported heavy bleeding ($P = 0.94$), familiarity with PBLACs (68% versus 63%; $P = 0.33$), pad use ($P = 0.13$), mobile completion ($P = 0.18$), age ($\rho = 0.08$; $P = 0.50$) or time per image ($\rho = 0.17$; $P = 0.16$) (Supplementary Table SIV). Raters who spent longer on each image ranked pads slightly better ($\rho = 0.25$; $P = 0.04$), as did raters on mobile devices (median $\rho$ with AH 0.90 versus 0.89; $P = 0.03$); neither result was adjusted for multiple testing. Raters spent less time per image as the survey progressed (median time per image 3.3 s for the cycle in the first position and 2.2 s for the cycle in the last), but the proportion of AH captured did not change with a cycle's position (−0.3% per position; 95% CI −0.9 to 0.3; $P = 0.29$; Supplementary Fig. S3).

##### ***Sensitivity analyses***

Adding back the 9 timing-only accounts that completed the first session ($n = 78$) gave $\alpha$ 0.84, 62% of AH captured, a cycle bias of −45.0 ml and an HMB sensitivity of 46% (Supplementary Table SII). The 60 flagged accounts that completed the first session agreed less with each other ($\alpha$ 0.69), ranked pads less well (median $\rho$ 0.84 versus 0.89) and captured 54% of AH; adding all of them ($n = 129$) gave $\alpha$ 0.78, 59% of AH captured, a cycle bias of −48.6 ml and an HMB sensitivity of 42%. Adding back the two accounts whose ratings were unrelated to AH ($n = 71$) gave $\alpha$ 0.82, 62% of AH captured, a cycle bias of −44.7 ml and an HMB sensitivity of 46.5%. None of these analyses changed the conclusions.

### Supplementary Text

#### *Rating instructions shown to raters*

The following text appeared on the 'How to rate the pads' screen before rating began and could be reopened at any time during the survey.

> How to rate the pads
>
> For each pad you'll see two photos. Rate the BACK OF PAD photo (on the left).
>
> On smaller screens, the back-of-pad photo appears above the front-of-pad photo.
>
> Why the back? Modern pads pull blood away from the top layer and into the core, so the top can look cleaner than the pad really is. The back shows how far the blood has actually spread, and it looks more consistent across pad brands.
>
> The 5 pictures go from least to most blood. Pick the one that looks closest to the pad.
>
> The pictures match the pad type shown in the top right corner (long or overnight).
>
> You'll rate 117 pads in 8 groups. Each group ('Period 1 of 8', etc.) is all the pads one person used during one period. It isn't about your own period.
>
> This chart comes from Magnay et al., 2013.
>
> Questions? Email [study contact e-mail address].

On each rating screen, under the heading 'PBLAC Score', the prompt read: 'Looking at the back of pad image, select the matching pictogram.' The five pictures for the pad's type (long or overnight) were shown as buttons, without numbers or volumes.

#### *Privacy Notice*

The following text was shown before registration.

> Your participation in this study is voluntary. Your responses will be used for research purposes to evaluate methods of assessing menstrual blood loss.
>
> The research team will use your email to invite you to repeat the survey about 2 weeks after you finish and to send your gift card after both surveys are complete. Before rating, we ask a few self-reported questions (year of birth, race/ethnicity, usual period products, typical menstrual flow, any clinician diagnosis of heavy bleeding, and PBLAC familiarity) to describe the participant group; you may choose "Prefer not to say" for race/ethnicity. We also record technical details, including IP address, browser information, and completion time, to help review participation and prevent misuse.
>
> Results may be used in reports, publications, or regulatory submissions, but individual participants will not be identified.
>
> This study was reviewed by Rapid IRB (IRB00014585) and determined to be exempt on October 22, 2026.
>
> By continuing, you acknowledge the study's purpose and consent to participate.

The photos in this study show used pads with menstrual blood.

Questions? Email [study contact e-mail address].

**Supplementary Table SI** Cycle-order sequences used to counterbalance presentation.

| Sequence | Position 1 | 2 | 3 | 4 | 5 | 6 | 7 | 8 | Raters, n |
|---|---|---|---|---|---|---|---|---|---|
| A | 7 | 1 | 2 | 5 | 6 | 8 | 4 | 3 | 9 |
| B | 1 | 5 | 7 | 8 | 2 | 3 | 6 | 4 | 7 |
| C | 5 | 8 | 1 | 3 | 7 | 4 | 2 | 6 | 8 |
| D | 8 | 3 | 5 | 4 | 1 | 6 | 7 | 2 | 10 |
| E | 3 | 4 | 8 | 6 | 5 | 2 | 1 | 7 | 9 |
| F | 4 | 6 | 3 | 2 | 8 | 7 | 5 | 1 | 8 |
| G | 6 | 2 | 4 | 7 | 3 | 1 | 8 | 5 | 9 |
| H | 2 | 7 | 6 | 1 | 4 | 5 | 3 | 8 | 9 |

Numbers are the cycle numbers used in the main text (ordered by alkaline hematin total). Each cycle appears once in each position and immediately follows every other cycle once (Williams design). Sequences were assigned in rotation in the order raters started the survey. In the retest, each rater saw the eight cycles in the reverse of their first-session order; the order of pads within each cycle was the same for every rater in both sessions.

**Supplementary Table SII** Data-quality checks and sensitivity analyses.

*A. Rules as applied*

| Rule | Indicator type listed in the protocol | Rule and cut-off as applied | Accounts flagged, n | Of which completed session 1, n |
| --- | --- | --- | --- | --- |
| 1 | Hosting-provider or data-centre IP address; repeated network characteristics | Phone (Android) connecting through an IP address owned by Clouvider, OVH or M247 | 27 | 27 |
| 2 | Synchronized registration patterns | Windows computer using Chrome, account created within 75 s of another such account (any window of 75–90 s gives the same accounts) | 19 | 19 |
| 3 | Hosting-provider or data-centre IP address | IP address owned by another hosting provider (IT7NET, Tzulo, Host Universal) or M247 on a Mac computer; Apple iCloud Private Relay and content-delivery networks (Fastly, Akamai, Google) not counted | 4 | 4 |
| 4 | Abnormal response behaviour | Spearman correlation between the account’s ratings and pad AH volumes <0.3 (no remaining account that finished had a value between 0.18 and 0.73) | 1 | 1 |
| 5 | Synchronized registration patterns; other documented evidence | Account created between about 22:30 on 2 November and 09:30 on 3 November (Pacific time), a window in which all other accounts were flagged by rules 1–4 | 11 | 9 |
| All | | | 62 | 60 |

*B. Sensitivity analyses*

| Raters included | n | Krippendorff’s α | AH captured, % | Cycle bias, ml | HMB sensitivity, % | Median $\rho$ with AH |
| --- | --- | --- | --- | --- | --- | --- |
| Main analysis | 69 | 0.86 | 62 | −44.1 | 47 | 0.89 |
| Main + timing-only (rule 5) accounts that completed session 1 | 78 | 0.84 | 62 | −45.0 | 46 | 0.89 |
| Flagged accounts that completed session 1 only | 60 | 0.69 | 54 | −53.8 | 35 | 0.84 |
| Main + all flagged accounts that completed session 1 | 129 | 0.78 | 59 | −48.6 | 42 | 0.88 |
| Main + the two accounts whose ratings had $\rho < 0.3$ with AH | 71 | 0.82 | 62 | −44.7 | 46 | 0.89 |

The types of check were specified in the protocol before enrolment; the specific rules and cut-offs were set after enrolment closed and all first sessions were complete, by one author who was not blinded to the ratings. Rules were applied in order, and each account is counted under the first rule it met. Network ownership was looked up with an offline IP-address database (geoip2fast). One account on a hosting network that otherwise appeared genuine was not flagged; it did not complete session 1. Of the two accounts whose ratings had $\rho < 0.3$ with AH, one also met rule 1 and is counted there. Specificity was 100% in all analyses. AH, alkaline hematin; HMB, heavy menstrual bleeding.

**Supplementary Table SIII** Pad-level results by alkaline hematin volume.

| AH volume, ml | Pads, n (long/overnight) | Mean AH, ml | Mean rater estimate, ml | Raters, % of AH | Users in hand, % of AH | Closest picture, % of AH | Ratings below AH, % | Closest picture chosen, % | Krippendorff’s α |
| --- | --- | --- | --- | --- | --- | --- | --- | --- | --- |
| <2 | 28 (18/10) | 0.8 | 0.8 | 97 | 96 | 101 | 48 | 78 | 0.51 |
| 2 to <5 | 28 (10/18) | 3.4 | 2.9 | 87 | 110 | 99 | 71 | 39 | 0.51 |
| 5 to <10 | 23 (8/15) | 6.9 | 5.2 | 76 | 90 | 89 | 81 | 35 | 0.48 |
| 10 to <15 | 15 (8/7) | 12.2 | 7.0 | 57 | 53 | 92 | 93 | 32 | 0.33 |
| ≥15 | 23 (9/14) | 20.8 | 11.1 | 53 | 55 | 64 | 100 | 64 | 0.37 |

Percentages of AH are the sum of estimates divided by the sum of AH volumes in the band. Krippendorff’s α (ordinal) is calculated within each band. AH, alkaline hematin.

**Supplementary Table SIV** Rater characteristics and accuracy (exploratory).

| Characteristic | n (yes / no) | AH captured, median % | P | Spearman ρ with AH, median | P |
| --- | --- | --- | --- | --- | --- |
| Usual flow heavy or very heavy (yes vs no) | 17 / 52 | 68 vs 63 | 0.35 | 0.89 vs 0.89 | 0.93 |
| Told by a health professional that bleeding was heavy (yes vs no or not sure) | 15 / 54 | 63 vs 63 | 0.94 | 0.89 vs 0.89 | 0.62 |
| Had heard of or used PBLACs (yes vs never heard of them) | 19 / 50 | 68 vs 63 | 0.33 | 0.89 vs 0.89 | 0.44 |
| Usually uses pads (yes vs no) | 54 / 15 | 65 vs 60 | 0.13 | 0.89 vs 0.90 | 0.42 |
| Registered on a mobile device (yes vs no) | 44 / 25 | 66 vs 63 | 0.18 | 0.90 vs 0.89 | 0.03 |
| Age (Spearman ρ) | 69 | $\rho = 0.08$ | 0.50 | $\rho = 0.04$ | 0.73 |
| Median seconds per image (Spearman ρ) | 69 | $\rho = 0.17$ | 0.16 | $\rho = 0.25$ | 0.04 |
| Session duration (Spearman ρ) | 69 | $\rho = 0.19$ | 0.12 | $\rho = 0.23$ | 0.06 |
| Usual flow, three groups (light, moderate, heavy; Kruskal–Wallis) | 63 | – | 0.30 | – | – |

For each rater, AH captured is the sum of estimates over all 117 pads divided by the total AH volume, and Spearman ρ is the correlation between the rater’s picture choices and pad AH volumes. Binary comparisons used the Mann–Whitney U test. The three-group flow comparison excludes raters whose flow varied or who did not currently have periods. P values are not adjusted for multiple testing. AH, alkaline hematin; PBLAC, pictorial blood loss assessment chart.

**Supplementary Table SV** Classification of heavy menstrual bleeding at other thresholds for the raters’ estimates (exploratory).

| Threshold applied to rater estimate, ml | Sensitivity, % | Specificity, % |
| --- | --- | --- |
| 40 | 98 | 68 |
| 50 | 94 | 95 |
| 60 | 78 | 100 |
| 70 | 61 | 100 |
| 80 | 47 | 100 |

The reference classification was always AH total >80 ml (six heavy and two non-heavy cycles; 414 and 138 rater–cycle pairs). These thresholds were examined in the same eight cycles and require independent validation. AH, alkaline hematin.

**Supplementary Table SVI** GRRAS checklist (Kottner et al., 2011).

| Item | Recommendation | Where reported |
| --- | --- | --- |
| 1 | Identify in title or abstract that interrater/intrarater reliability or agreement was investigated | Title; Abstract |
| 2 | Name and describe the diagnostic or measurement device of interest explicitly | Materials and methods (pictogram paragraph); Supplementary Methods: Rating instrument |
| 3 | Specify the subject population of interest | Materials and methods (source study and image set); Supplementary Methods: Image set; Table II |
| 4 | Specify the rater population of interest (if applicable) | Materials and methods (recruitment and eligibility) |
| 5 | Describe what is already known about reliability and agreement and provide a rationale | Introduction |
| 6 | Explain how the sample size was chosen; state the determined number of raters, subjects/objects and replicate observations | Materials and methods (recruitment; image set); Supplementary Methods: Sample size |
| 7 | Describe the sampling method | Materials and methods (recruitment; image set); Supplementary Methods: Data-quality checks |
| 8 | Describe the measurement/rating process (e.g. time interval between repeated measurements, availability of clinical information, blinding) | Materials and methods (rating procedure and retest); Supplementary Methods: Survey procedure |
| 9 | State whether measurements/ratings were conducted independently | Materials and methods (rating procedure and retest); Supplementary Methods: Survey procedure |
| 10 | Describe the statistical analysis | Materials and methods (statistical analysis); Supplementary Methods: Statistical analysis |
| 11 | State the actual number of raters and subjects/objects that were included and the number of replicate observations | Results (first paragraph); Fig. 1 |
| 12 | Describe the sample characteristics of raters and subjects (e.g. training, experience) | Results (first two paragraphs); Table I; Table II |
| 13 | Report estimates of reliability and agreement, including measures of statistical uncertainty | Results; Table III |
| 14 | Discuss the practical relevance of results | Discussion |
| 15 | Provide detailed results if possible (e.g. online) | Supplementary Tables SI–SV; Supplementary Figs S1–S3 |

GRRAS, Guidelines for Reporting Reliability and Agreement Studies.

### Supplementary figures

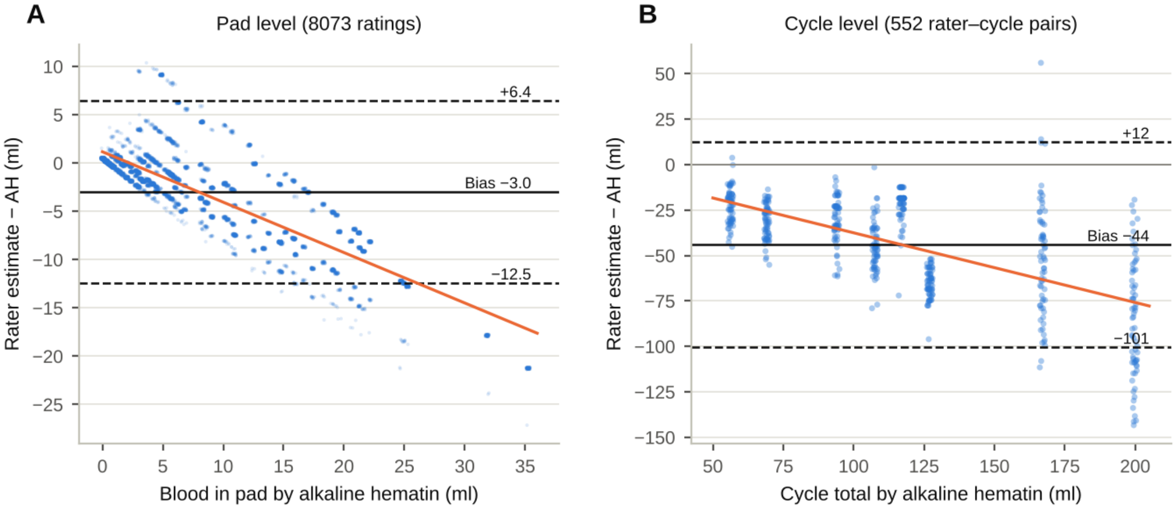


**Supplementary Figure S1.** Bland–Altman plots of raters' estimates against alkaline hematin (AH). (A) Pad level (8073 ratings; small random jitter added to show overlapping points). (B) Cycle level (552 rater–cycle pairs). Solid black lines show the bias and dashed lines the 95% limits of agreement, estimated from crossed variance components to account for repeated measurements. The orange line shows the regression of the difference on AH (proportional bias).

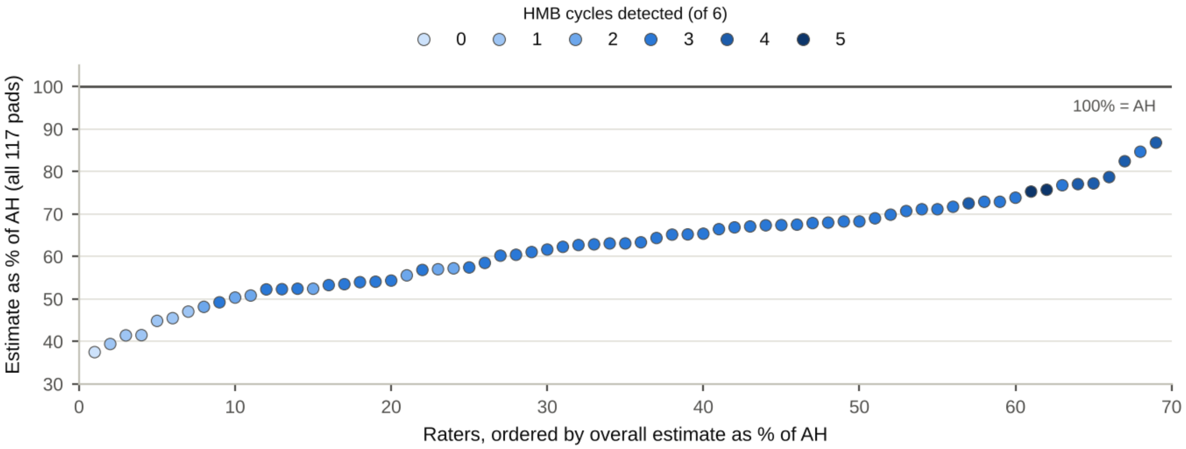


**Supplementary Figure S2.** Each rater's overall estimate as a percentage of alkaline hematin (AH) across all 117 pads, ordered from lowest to highest, shaded by the number of the six heavy menstrual bleeding (HMB) cycles the rater classified as HMB.

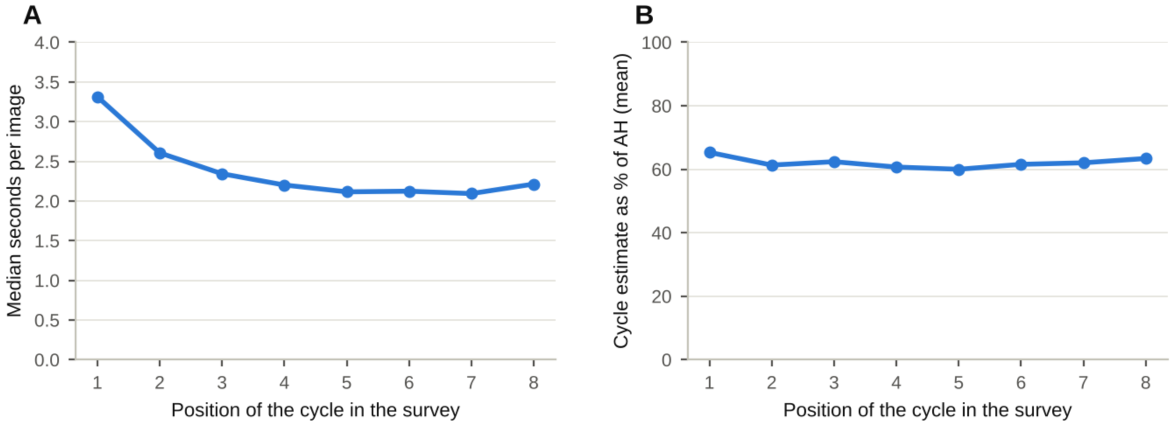


**Supplementary Figure S3.** Effect of a cycle's position in the survey. (A) Median time spent per image. (B) Mean cycle estimate as a percentage of alkaline hematin (AH). Cycle order was counterbalanced with eight sequences in which each cycle appeared once in each position; because each sequence was used by 7–10 raters (Supplementary Table SI), positions were nearly but not exactly balanced.

#### Supplementary Protocol

Study protocol, version 2 (10 October 2026), written before recruitment began. The pages that follow reproduce the protocol as written.

### Research Study Protocol

**Study Title:** Inter-Rater and Test–Retest Reliability of Pictorial Blood Loss Estimates from Photographs of Used Menstrual Pads Compared with Alkaline Hematin

**Study Type:** Observational, cross-sectional, online reliability and agreement study with repeated assessments

**Study Organization:** Quantiflow (TheraNova)

**Protocol Version:** Version 2 (10 October 2026)

#### 1. Background and Rationale

Heavy menstrual bleeding (HMB) affects an estimated 18–32% of women and can negatively impact quality of life and contribute to iron deficiency and anemia. Although clinical definitions of HMB emphasize its impact on physical, social, emotional, or material quality of life, menstrual blood loss (MBL) exceeding 80 ml per cycle remains the standard research threshold.

The alkaline hematin (AH) assay is the laboratory reference standard for measuring MBL, but it requires every used menstrual product to be collected and chemically processed, making it impractical for routine clinical use. Pictorial blood loss assessment charts (PBLACs) offer a practical alternative by allowing individuals to compare visible blood staining on used products with standardized reference illustrations assigned to specific blood volumes.

Although PBLACs are widely used, their sensitivity for HMB varies and larger blood losses tend to be underestimated. Most prior validation studies compare each individual's chart score with AH measured on their own products. Limited research has evaluated how consistently a large panel of lay raters scores the same real used pads from photographs, how much of the estimation error stems from the chart's fixed picture volumes, or how stable an individual's ratings are upon repeat assessment. This study will evaluate the reliability and agreement with AH of photo-based PBLAC scoring.

#### 2. Study Objectives

##### 2.1 Primary Objectives

1. **Inter-rater reliability:** Determine the extent to which different raters assign the same or similar PBLAC categories to identical photographs of used menstrual pads.
2. **Test–retest reliability:** Determine the consistency of individual raters' PBLAC ratings when the same photographs are assessed approximately 14 days apart.
3. **Agreement with AH:** Evaluate agreement between PBLAC-derived blood volume estimates and AH-measured blood volumes at both the individual-pad and menstrual-cycle levels.
4. **HMB classification:** Assess the ability of PBLAC-derived cycle totals to classify cycles exceeding 80 ml of AH-measured blood loss versus those at or below 80 ml.

##### 2.2 Secondary Objectives

- Evaluate whether PBLAC estimation errors vary by pad blood volume and pad type (long vs. overnight).
- Quantify the contribution of the chart's fixed picture volumes to underestimation using a closest-picture analysis.
- Compare photo-based PBLAC estimates with the original pad users' in-hand PBLAC scores from the source study.
- Explore associations between rater characteristics, survey behavior, presentation order, and rating accuracy.

#### 3. Study Design

This is a fully crossed, cross-sectional online study of reliability and agreement with a repeated assessment. Every participating rater will evaluate the same set of 117 used menstrual pad image pairs (front and back photographs) across two sessions:

- **Session 1:** Initial assessment of all 117 pad-image sets.
- **Session 2:** Repeat assessment of the same 117 pad-image sets approximately 14 days after completing Session 1.

No new menstrual products will be collected from survey participants, and no clinical interventions or medical procedures will be performed.

#### 4. Study Materials

##### 4.1 Menstrual Pad Image Dataset

The study will use 117 previously collected pad-image sets representing eight menstrual cycles from eight participants in a prospective three-site validation study of a photo-based MBL metric (Fahey et al., 2026). In that source study, participants photographed the front and back of each used Always Ultra-Thin pad on a calibration mat using a smartphone application and returned the pads for independent laboratory AH analysis.

| Characteristic | Description |
| --- | --- |
| Total pad-image sets | 117 (53 long, 64 overnight) |
| Menstrual cycles | 8 (6 heavy [>80 ml], 2 non-heavy [≤80 ml]) |
| Pad brand | Always Ultra-Thin |
| Photographs | Front and back of each used pad |
| Reference measurement | Alkaline hematin (AH) |
| Comparator | Original pad users' in-hand PBLAC scores |

The eight cycles were selected from the source study's validation set (which was not used to develop that study's algorithm) to represent a range of cycle volumes, including both heavy and non-heavy cycles. Because this is a non-random, purposive sample of cycles, this will be acknowledged as a study limitation. For each cycle, the reference total will be the sum of the AH volumes of the photographed pads so that raters' estimates and the reference always cover the exact same pads. Where source-study participants reported pads not returned for AH analysis, those cycle totals will be noted as minimum values.

Each image set will be linked to its unique pad identifier, menstrual cycle identifier, pad type, AH-measured blood volume (ml), original user's in-hand PBLAC choice, and recorded chronological order of pad use.

#### 4.2 PBLAC Reference Instrument

Raters will use the five-category menstrual pictogram developed for pads containing superabsorbent polymers (Magnay et al., 2013, 2014), with separate illustration sets for long and overnight pads. Selected categories will be converted to blood volumes during analysis:

| PBLAC Category | Long Pad (ml) | Overnight Pad (ml) |
| --- | --- | --- |
| 1 | 0.5 | 0.5 |
| 2 | 1.5 | 2.0 |
| 3 | 3.5 | 4.5 |
| 4 | 6.5 | 8.0 |
| 5 | 12.5 | 14.0 |

Raters will see only the five illustrations for the corresponding pad type and will never be shown the numerical blood volumes. The survey will not include items for clots, flooding, or blood outside the pad; cycle totals will reflect only the blood represented by the photographed pads.

### 5. Study Population and Recruitment

#### 5.1 Eligibility Criteria

Participants must meet all of the following criteria:

1. Aged 18 years or older.
2. Self-identify as a woman.
3. Have menstruated at least once.
4. Willing to view photographs of used menstrual pads in an online survey.

#### 5.2 Recruitment

Participants will be recruited via posts on social media platforms (Instagram and LinkedIn). Recruitment materials will briefly describe the study purpose, eligibility criteria, expected time commitment, and compensation. Interested individuals will be directed to the web-based survey platform.

#### 5.3 Sample Size

No formal statistical power calculation will be performed. The study sets a pragmatic minimum of approximately 30 raters completing Session 1, with a target of 50 raters (at which the 95% CI for the between-rater SD of cycle totals spans approximately 0.84 to 1.25 times the estimate), and allows enrollment beyond this target. All eligible raters who complete all 117 ratings in Session 1 and pass data-quality checks will be included in the primary analysis.

### 6. Consent, Privacy, and Compensation

Before registering, participants will review a Privacy Notice explaining the voluntary nature of the study, the presence of photographs showing menstrual blood, the baseline questions asked, the two-session structure, the use of e-mail addresses for retest invitations and compensation, the logging of technical data (IP address, browser information, and timestamps) for data-quality review, and the use of de-identified results in publications or regulatory submissions. Continuing past the Privacy Notice will constitute consent, consistent with an exempt IRB determination.

Participants who complete both Session 1 and Session 2 will be eligible to receive a US$15 gift card.

### 7. Study Procedures

#### 7.1 Session 1: Initial Assessment

1. **Registration and consent:** Participants review the Privacy Notice and register with an e-mail address. A unique study identifier is assigned to each account.
2. **Baseline questionnaire:** Participants report birth year, race and ethnicity (with a "Prefer not to say" option), usual menstrual products, self-described usual flow, whether a healthcare professional has ever described their bleeding as heavy, and familiarity with PBLACs.
3. **Rating instructions:** Participants read instructions explaining how to use the five-category pictogram. Consistent with the pictogram's instructions (Singh et al., 2022), raters will be directed to judge primarily from the **back-of-pad** photograph. No practice items, worked examples, or feedback will be provided; instructions will remain accessible throughout the survey.

4. **Photograph presentation:** Each screen will display the back photograph (left, or top on small screens), the front photograph, a LONG or OVERNIGHT label, the survey position (e.g., "Period 1 of 8"), the five matching pictogram buttons, and the prompt: *"Looking at the back of pad image, select the matching pictogram."* Raters may navigate backward to revise earlier choices before final submission.
5. **Counterbalancing and order:** Pads will be grouped into eight cycle blocks and shown in chronological order of use within each cycle (pads without timestamps placed last). Cycle block order will be counterbalanced across raters using eight sequences (A–H) forming a Williams design, assigned in rotation as raters begin the survey.
6. **Completion:** Session 1 is complete upon submitting a category choice for all 117 pads. Each rater will complete the survey independently without access to other raters' choices or AH values.

#### 7.2 Session 2: Test–Retest Assessment

Approximately 14 days after completing Session 1, raters will receive an e-mail invitation to repeat the survey. Session 2 will present the identical 117 pad-image sets and pictogram options, with the eight cycle blocks in the reverse of each rater's Session 1 order and within-cycle pad order unchanged. Raters will not see their previous answers and will receive no feedback.

### 8. Data Collection and Management

The web application will record:

- **Participant characteristics:** Birth year, race/ethnicity, usual products, usual flow, clinician-reported HMB history, PBLAC familiarity.
- **Rating data:** Participant ID, session number, pad ID, final selected category, and response revisions.
- **Survey behavior:** Time spent per image, total session duration, and assigned presentation sequence.
- **Integrity metadata:** Registration timestamps, e-mail verification status, IP/network information, and browser/device details.

Direct identifiers (e-mail addresses) and technical metadata (IP addresses, browser details) will be stored separately from de-identified rating datasets and will not be shared publicly.

### 9. Data-Quality Control

Because social media recruitment is vulnerable to automated and fraudulent sign-ups, data-quality checks will be performed to identify duplicate, automated, or inauthentic participation. Potential integrity indicators include:

1. Hosting-provider or data-centre IP addresses.
2. Synchronized registration bursts.
3. Repeated or suspicious device or network characteristics.
4. Abnormal survey timing or response behavior (e.g., ratings unrelated to blood volume).
5. Other documented evidence of inauthentic participation.

Study-team test accounts and participants who do not rate all 117 pads in Session 1 will be excluded from the primary analysis. Sensitivity analyses will be conducted to assess the impact of exclusions on the primary findings.

### 10. Study Outcomes

#### 10.1 Primary Outcomes

- **Inter-rater reliability:** Agreement among raters on the ordinal five-category PBLAC scale and converted blood volumes across all 117 pads and eight cycles.
- **Test–retest reliability:** Agreement between Session 1 and Session 2 ratings by the same rater at the pad and cycle levels.
- **Agreement with AH:** Bias and 95% limits of agreement (LoA) between PBLAC-estimated volumes and AH-measured volumes at pad and cycle levels.
- **HMB classification:** Sensitivity, specificity, and accuracy of PBLAC cycle totals (>80 ml) against AH-defined HMB (>80 ml).

#### 10.2 Secondary Outcomes

- Exact and within-one-category pairwise agreement.
- Between-rater and within-rater standard deviations (SDs) of cycle totals in millilitres.
- Proportion of AH volume captured overall, by pad type, and across pad AH volume bands.
- Closest-picture shortfall (contribution of the chart's fixed picture volumes).
- Descriptive comparison with original pad users' in-hand PBLAC scores.
- Exploratory associations with rater characteristics, timing, and cycle presentation order.

### 11. Statistical Analysis Plan

#### 11.1 Data Preparation

Each selected PBLAC category will be mapped to its assigned volume (Section 4.2). For rater $i$, pad $j$, and menstrual cycle $c$, the estimated cycle blood loss is:

$$\widehat{MBL}_{ic} = \sum_{j \in c} \widehat{V}_{ij}$$

where $\widehat{V}_{ij}$ is the estimated blood volume for pad $j$. Estimation error is defined as:

$$Error = PBLACestimate - AHmeasurement$$

such that negative values indicate underestimation.

#### 11.2 Inter-Rater Reliability

- **Krippendorff's $\alpha$ (ordinal):** Calculated on picture categories overall, by pad type, and within AH volume bands, with 95% CIs from 2,000 bootstrap resamples of pads.
- **Intraclass correlation coefficients (ICCs):** Two-way random-effects, absolute-agreement, single-rater $ICC(A, 1)$ for picture categories, pad volumes, and cycle totals, plus consistency $ICC(C, 1)$ for cycle totals.
- **Pairwise agreement:** Proportion of rater pairs choosing the exact same picture or within one step, and median quadratic-weighted $\kappa$.
- **Absolute variability:** Between-rater SD for each cycle and pooled across cycles as the root-mean-square (RMS) SD; two-way ANOVA variance components for pad volume estimates.

#### 11.3 Agreement with Alkaline Hematin

Because every rater scores every pad and cycle, differences are not independent. Bias and 95% LoA will be estimated using a crossed variance-components model ($difference = bias + ratereffect + pad/cycleeffect + residual$) extending the Bland–Altman method to repeated measurements. Cycle-level 95% CIs will be obtained from 2,000 bootstrap resamples of raters (conditional on the eight cycles studied). Proportional bias will be assessed by regressing mean differences on AH volume. Results will also be stratified by pad type and AH volume bands ($< 2$, $2to < 5$, $5to < 10$, $10to < 15$, and $\geq 15ml$).

#### 11.4 HMB Classification

Cycles will be classified as HMB ($> 80ml$) or non-HMB ($\leq 80ml$) for both AH and rater estimates. Pooled sensitivity, specificity, and accuracy will be calculated across rater–cycle pairs with bootstrap 95% CIs. Inter-rater agreement on binary HMB status will be measured with Fleiss' $\kappa$. Alternative thresholds (40–70 ml) will be examined as exploratory analyses only.

#### 11.5 Closest-Picture Analysis

For each pad, the picture whose assigned volume is closest to the pad's AH volume will be identified and summed per cycle. The difference between AH and the closest-picture total will describe the shortfall associated with the chart's fixed volumes; the difference between the closest-picture total and raters' estimates will describe the additional shortfall associated with raters' choices. This decomposition is descriptive rather than causal.

#### 11.6 Original In-Hand PBLAC Comparison

Pad users' in-hand choices from the source study will be converted using the same volumes, summed by cycle, and compared descriptively with AH and photo raters' estimates (bias, LoA, HMB classification, and agreement with raters' median choice). Because assignment to in-hand versus photo scoring was not randomized, this is not a controlled comparison of formats.

#### 11.7 Test–Retest Reliability

Among raters completing both sessions, analyses will include exact and within-one-category agreement, per-rater quadratic-weighted $\kappa$, $ICC(A, 1)$ for pad categories and cycle totals, crossed variance-components mean change and 95% LoA, within-rater SD of cycle totals (square root of half the mean squared difference between sessions), and proportion of rater–cycle pairs with the same HMB classification across sessions.

#### 11.8 Exploratory and Sensitivity Analyses

Exploratory analyses (Mann–Whitney $U$, Kruskal–Wallis, Spearman $\rho$, and fixed-effects linear regression for cycle position) will evaluate associations between rater characteristics, timing, or presentation order and accuracy, without adjustment for multiple testing. Sensitivity analyses will repeat primary analyses after re-including accounts excluded by data-quality rules. All tests will be two-sided with $\alpha = 0.05$, conducted in Python 3.13.

### 12. Potential Risks and Benefits

- **Risks:** Minimal risk. Potential discomfort from viewing photographs of blood-stained pads or answering questions about menstrual history, and minimal risk of confidentiality loss mitigated by separating identifiers from rating data. Participants may withdraw at any time.
- **Benefits:** No direct medical benefit to participants. Results will inform the clinical and research use of pictorial menstrual blood loss assessment tools.

### 13. Study Timeline

| Study Activity | Planned Timing |
| --- | --- |
| Ethics review and survey preparation | Before recruitment (October 2026) |
| Image dataset preparation | Before survey launch |
| Recruitment, registration, and Session 1 | November 2026 |
| Session 2 invitation and retest collection | ~14 days after Session 1 |
| Data-quality review and statistical analysis | Following data lock |
| Manuscript preparation | Following completion of analyses |

### 14. Ethics, Reporting, and Dissemination

The study will be submitted for Institutional Review Board (IRB) review and conducted in accordance with the IRB determination. The study team will confirm that secondary use of source-study photographs, AH values, and in-hand scores is covered by applicable approvals. Results will be reported in accordance with the Guidelines for Reporting Reliability and Agreement Studies (GRRAS; Kottner et al., 2011) and disseminated via preprint and peer-reviewed publication.
